# Millimeter-scale wireless bioelectronic sensor networks for neonatal and pediatric intensive care

**DOI:** 10.64898/2026.12.19.26370680

**Authors:** Xinming Li, Yue Wang, Glingna Wang, Priscilla Fok, Sangwon Cha, Angela E. Xu, Vivien Yuqi Chen, Xinyi Jiang, Daniel Faucher, Philippe Lamer, Alyssa Maximov, Mingyu Zhou, Henrike L. Schmalfuss, Leah R. West, Sofia Seewald, Hanbang Hua, Jacob Trueb, Amey Kasbe, Kiona Y. Allen, Rohit S. Loomba, Yorman M. Gomez, Michelle M. Steltzer, Anthony R. Banks, Mingzheng Wu, Shuai Xu, Carolyn C. Foster, Guilherme M. Sant’Anna, John A. Rogers

## Abstract

Continuous physiological monitoring is central to neonatal and pediatric intensive care, yet conventional systems compete for limited skin area, interfere with caregiving, and require infrastructure often unavailable in resource-limited settings. Here, we present a family of millimeter-scale wireless bioelectronic button sensors that form time-synchronized, anatomically configurable networks for comprehensive physiological monitoring. Four sensor variants, each with a footprint of less than 1 cm², support continuous assessment of cardiac activity, respiration, blood oxygenation, temperature, motion, and body sounds. Interchangeable power modules permit battery replacement without disturbing the sensor–skin interface. Clinical studies in 14 preterm infants, including five weighing 1,000 g or less, and 14 pediatric cardiac intensive care patients demonstrate flexible, multisite monitoring that accommodates fragile skin, surgical dressings, and existing life-support equipment. Together, extreme miniaturization, modular reusability, low consumable requirements, and compatibility with portable smart devices establish a technological foundation for straightforward, affordable deployment of advanced physiological monitoring, with particular relevance to low- and middle-income countries.

## Introduction

Accurate, reliable physiological monitoring is a critical element of modern neonatal and pediatric care, yet often entirely absent in low- and middle-income countries (LMICs). Approximately 2.3 million newborns die annually within the first 28 days of life, with the majority of deaths occurring in the Global South (*1*). Although preterm and low-birth-weight infants account for only 12–15% of live births, they contribute to approximately 70% of neonatal deaths (*2–4*). An estimated 71% of such deaths could be prevented through high coverage and quality of evidence-based interventions (*5*). In addition, congenital heart disease (CHD) is the most common congenital anomaly worldwide, affecting approximately 1.35 million newborns annually, yet delays in diagnosis and/or treatment occur in up to 85% of cases in LMICs (*6*, *7*). Major causes of neonatal and pediatric mortality, including sepsis and respiratory distress, are frequently associated with changes in core vital signs. Therefore, continuous, real-time monitoring of cardiac activity, respiration, oxygenation, and temperature supports early recognition of clinical deterioration, assessment of treatment responses, and timely intervention. These data also facilitate patient triage, which is particularly important in LMICs facing shortages of trained healthcare providers. However, equipment costs, maintenance requirements, and infrastructure gaps restrict access to critical monitoring platforms in resource-limited hospitals (*8*, *9*). Extending access demands hardware and data systems that combine reliable, robust measurements with designs that emphasize not only accuracy but also cost effectiveness and deployability as key engineering metrics of performance.

Even in high-income countries (HICs), conventional monitoring systems pose practical challenges for healthcare workers, patients and caregivers. Specifically, such measurement platforms require separately attached, wired interfaces: adhesive electrocardiography (ECG) electrodes for cardiac and impedance-derived respiratory signals; a peripheral photoplethysmography (PPG) probe for oxygen saturation; a skin-temperature sensor; and, when needed, an intermittent blood-pressure cuff (*10*, *11*). These electrodes, wraps, adhesives and cables occupy areas of skin often needed for respiratory support, vascular access, feeding tubes, and clinical examination, thereby obstructing physical exam findings. Additional complications follow from the (1) disruption of the fragile neonatal skin barrier through repeated adhesive application and removal (*12*); (2) frequent handling and sub-optimal positioning of vital supports around the infant, potentially increasing the risk of infection (*13*, *14*); (3) obstruction of routine care, including repositioning, transfers, feeding, and kangaroo care (KC, demonstrated to reduce mortality, with additional neurodevelopmental and behavioral benefits) (*15–20*); and (4) parental psychological distress associated with the network of sensors and wires attached to their infant (*21*). Existing systems also complicate transitions between hospital units or from the hospital to home for children who require ongoing, lower-intensity monitoring (*22*, *23*).

Emerging classes of soft, skin-interfaced wireless bioelectronic technologies offer attractive options that address needs relevant to both HICs and LMICs. Platforms with skin-like properties can provide battery-free, time-coordinated wireless alternatives for chest ECG and peripheral PPG through near-field coupling (NFC) for wireless power transfer and communication (*11*, *24*). Advanced versions that use battery power and Bluetooth Low Energy (BLE) platforms remove the dependence on a nearby power-transmitting antenna and expand the data rates and wireless communication range (*25*). These technologies additionally extend sensing modalities to include acousto-mechanical signatures of cardiopulmonary activity, body posture and overall physical movements, beyond conventional vital signs and the current standard of care (*26*, *27*), with clinical utility in LMICs (*28*, *29*). Such systems overcome many challenges associated with traditional approaches, but two serious limitations remain: (1) the areas of skin contact can exceed 20 cm², thereby restricting use in extremely preterm infants or older patients with limited skin suitable for sensor placement (e.g. post-surgical incisions, burns, or congenital malformations), competing with areas needed for medical support, and (2) the ultrathin, soft mechanical designs can limit cycles of application and removal due to cumulative material fatigue, reducing reusability and increasing the daily cost of patient monitoring.

These considerations motivate monitoring systems that preserve high-fidelity sensing while minimizing interference with clinical care and infant-parent interactions in both high- and low-resource settings. Miniaturization reduces skin-contact area and facilitates the placement of multiple sensing units around anatomical features, dressings, and existing equipment for time-synchronized, multimodal recordings. Mechanically robust designs support repeated reuse under demanding conditions, particularly in resource-constrained settings with limited maintenance support and replacement budgets (*9*). Replaceable power supply units further enable extended use without repeated sensor removal, reducing the disturbance to sensitive skin.

This study presents a family of wireless ‘button’ sensors that meet these requirements. Each button sensor body occupies a skin-contacting area of less than 1 cm² and millimeter-scale thickness, supporting configurable, multisite placement according to patient size, positioning, and clinical access requirements. A detachable power supply module permits battery replacement while the sensor remains attached to the skin. The button sensor family supports continuous, synchronized recordings of ECG, PPG, forehead electrophysiological activity, local skin temperature, posture, movement, and body acoustics, including cardiac, airway, and gastrointestinal sounds. Derived measurements include heart rate (HR), heart rate variability (HRV), peripheral oxygen saturation (SpO_2_), and complementary estimates of respiratory rate (RR) from ECG, PPG, chest and abdominal motions, and airway sounds.

Deployments in neonatal intensive care units (NICUs) demonstrate continuous, multi-site monitoring in extremely preterm infants weighing 1,000 g or less, with extremely fragile skin, limited body surface area, and extensive requirements for ongoing clinical intensive care. In the cardiac intensive care unit (CICU), versatile placement accommodates surgical dressings and existing clinical leads, while recordings from pediatric patients preserve essential cardiopulmonary features associated with cardiac, airway, and pulmonary abnormalities. Comparisons with bedside reference systems show good agreement and, in some cases, fewer motion artifacts in the button sensor recordings. These studies clearly illustrate the practical benefits of the technology in some of the most challenging settings for delicate neonatal support and complex pediatric cardiorespiratory care. These foundations in medical engineering science establish routes for easy access to precise physiological information across diverse infant populations with minimal burden, maximum versatility and cost efficiency, relevant to all patients, anywhere, from the wealthiest to the poorest regions of the world.

## Results

### A family of sensors for comprehensive physiological monitoring

The independently powered wireless button sensors comprise four types: ECG and PPG (10 × 8 mm each), and mechano-acoustic and inertial (8 mm in diameter each) (**Fig. 1a–d, S1–4**). Each button sensor carries sensing elements on its skin-facing surface and magnetic electrical contacts on its outward-facing surface. A detachable battery module connects to these contacts and releases with a gentle tilting motion while the button sensor remains attached to the skin. All four button sensors are approximately 1.7 mm thick, with footprints of less than 1 cm² each.

**Figure 1.**
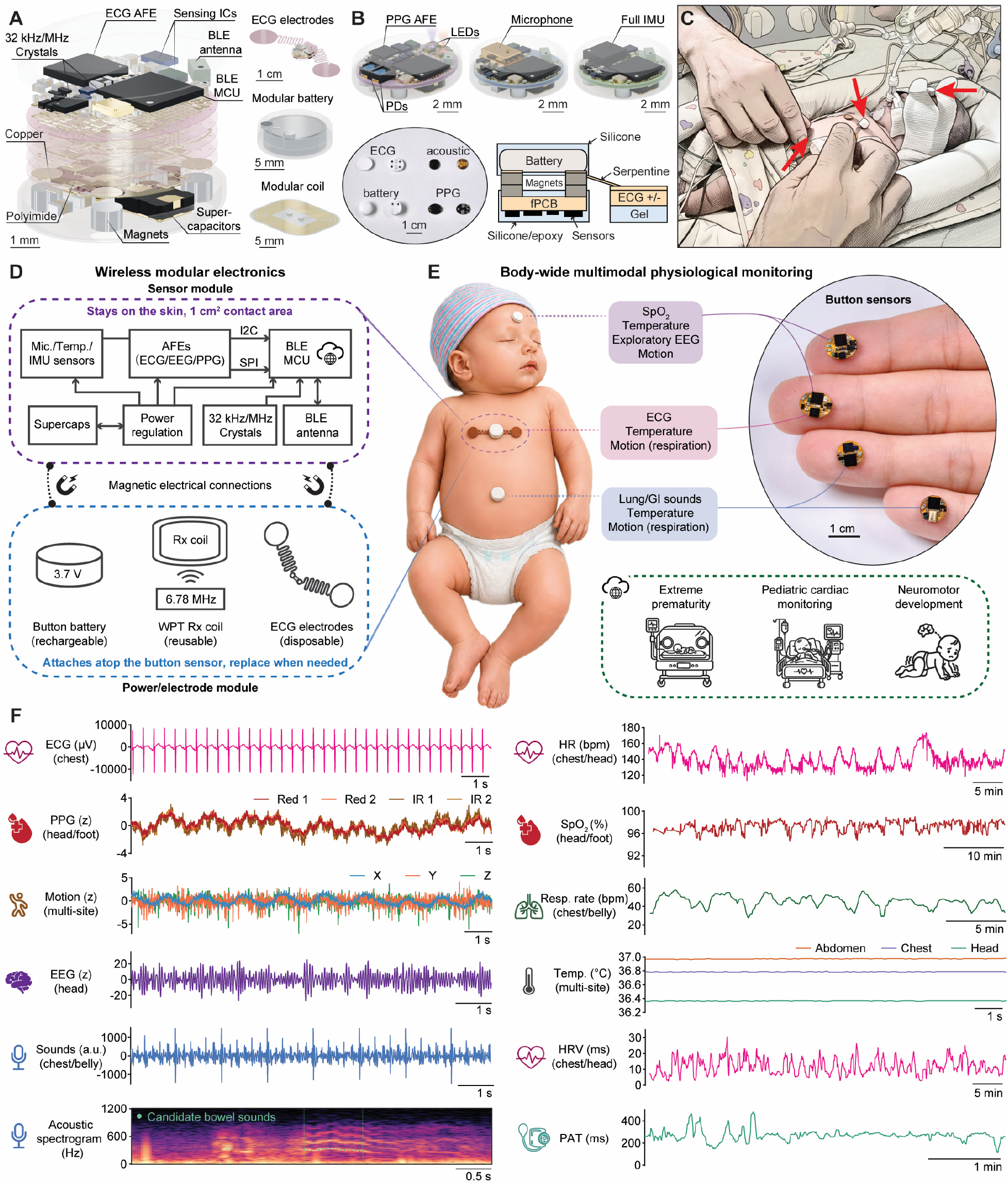
Networks of miniaturized button sensors for wireless, multisite, body-wide physiological monitoring. **(A)** Exploded three-dimensional (3D) rendering of the electrocardiography (ECG) button sensor, highlighting the principal electronic components and modular, magnetically coupled interfaces for detachable ECG electrodes, a rechargeable battery, and an optional receiver coil for battery-free operation via wireless power transfer. **(B)** 3D renderings of the photoplethysmography (PPG), acoustic, and dedicated inertial button sensors; photographs of the encapsulated devices and rechargeable battery modules; and a schematic cross-sectional illustration of the magnetic interfaces that connect the sensor electronics to the detachable battery and electrode assemblies. **(C)** Computer-generated illustration of simultaneous deployment of three sensors on a neonatal subject, with the ECG, PPG, and acoustic buttons positioned on the chest, forehead, and abdomen, respectively. **(D)** Schematic illustration of the electronic architecture, showing the sensing, communication, and power-management circuits and their connections to the interchangeable power and electrode modules. **(E)** Computer-generated illustration of anatomically distributed sensor placement, corresponding sensing modalities, and study populations investigated in this work, accompanied by a photograph of unpackaged button sensors positioned on the fingertips of an adult. **(F)** Representative physiological waveforms and derived vital-sign parameters acquired through simultaneous, multisite, multimodal wireless recordings using the button sensor family.

**Figure 2.**
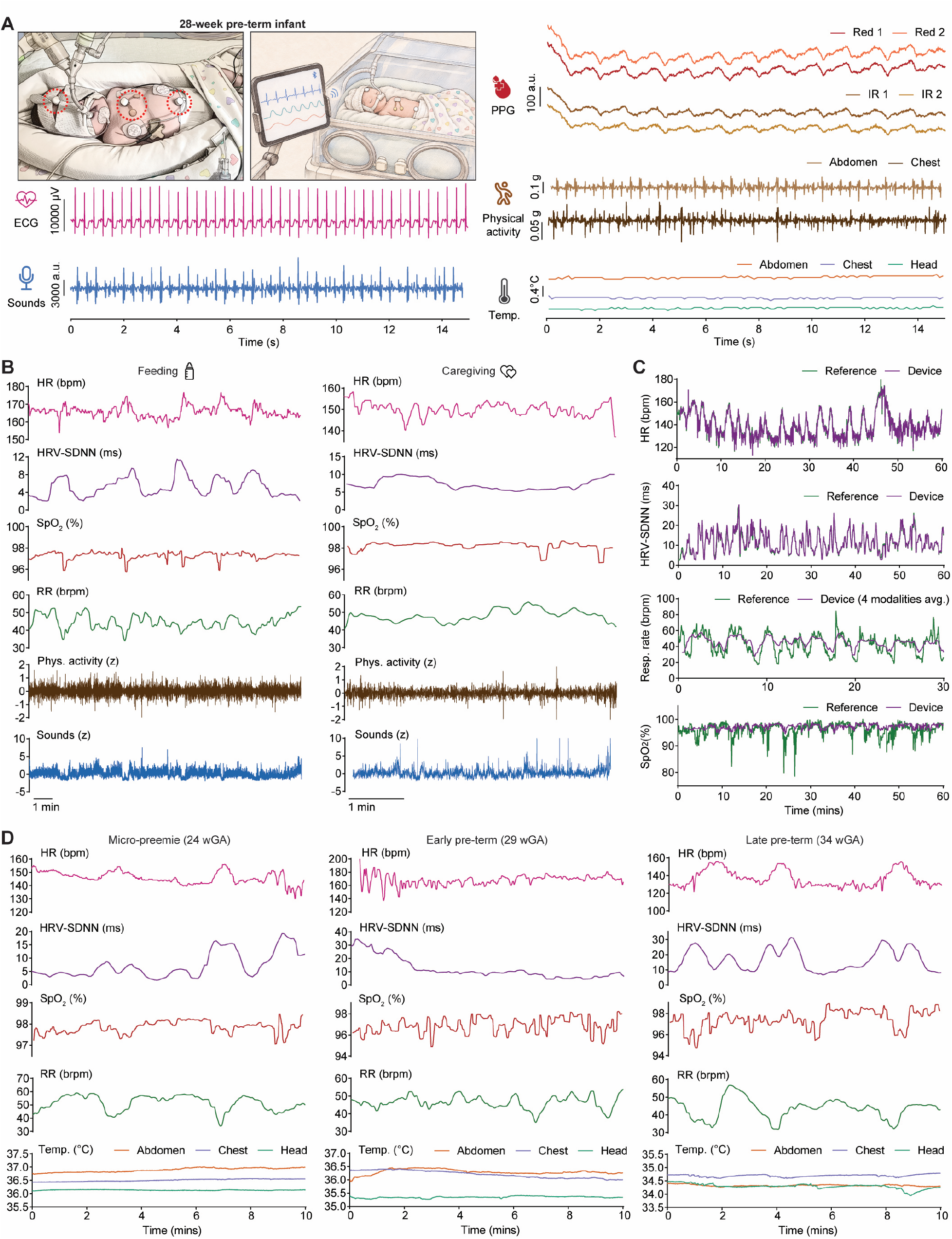
Multisite, multimodal monitoring in preterm infants. **(A)** Computer-generated illustrations of multisite deployment of button sensors on an extremely preterm infant in the neonatal intensive care unit (NICU), the Bluetooth Low Energy (BLE) acquisition setup, and representative raw ECG, PPG, acoustic, motion, and temperature recordings. **(B)** Simultaneous multimodal physiological recordings from a preterm infant during annotated feeding and caregiving intervals, illustrating changes in vital signs, physical motions, and acoustic activities. **(C)** Time-aligned comparisons of device-derived HR, HRV, RR, and SpO₂ with corresponding clinical reference measurements. **(D)** Representative multimodal vital-sign recordings from preterm infants at various gestational ages, illustrating interindividual variations in cardiorespiratory activity, oxygenation, and local skin temperature across different stages of prematurity.

**Figure 3.**
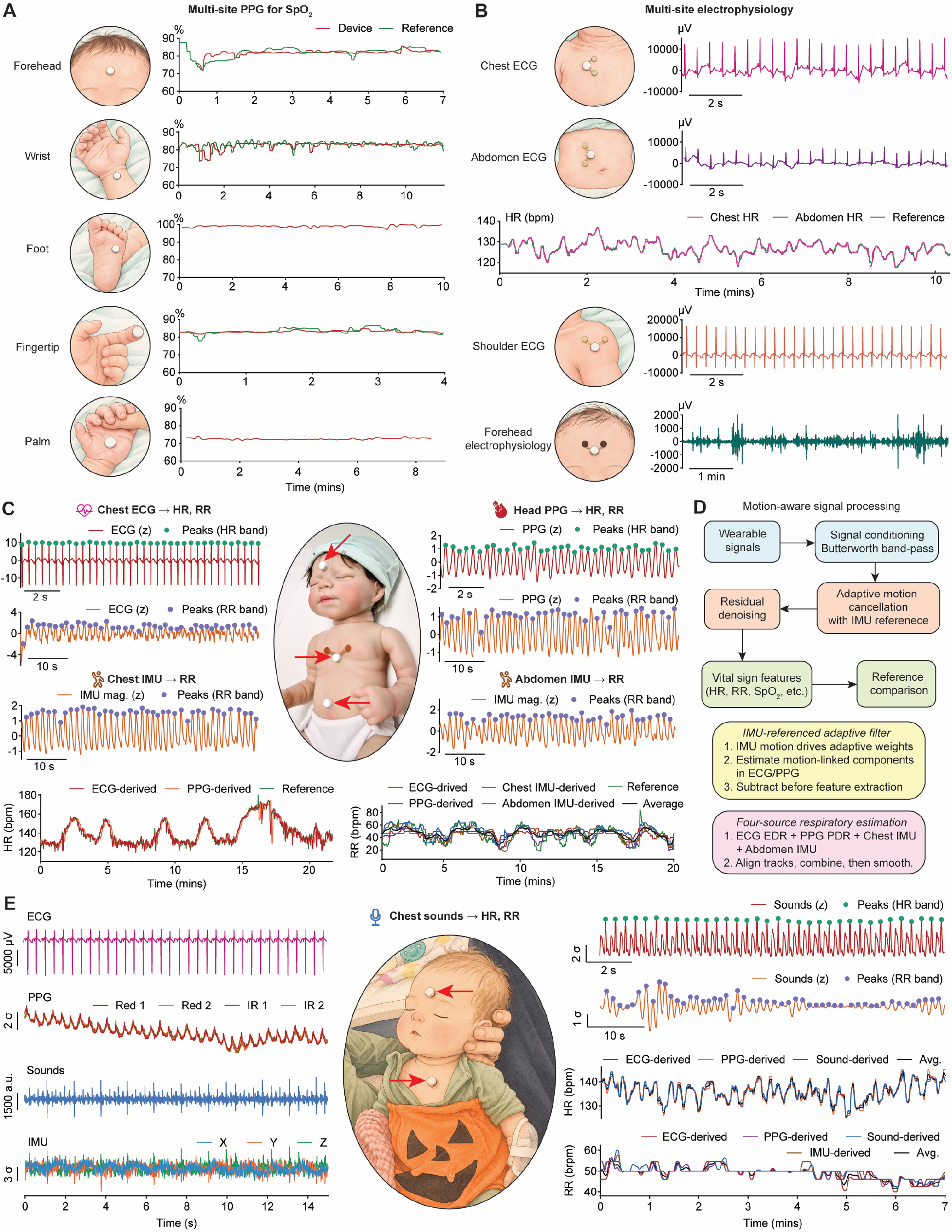
Versatile anatomical placements and complementary sensing pathways. **(A)** PPG-derived measurements of SpO₂ from the forehead, wrist, foot, fingertip, and palm of different patients, with paired clinical reference recordings where available. **(B)** ECG recordings from the chest, abdomen, and shoulder, including simultaneous chest and abdominal heart-rate estimates compared with the clinical reference, and electrophysiological recordings from the forehead. **(C)** Electrical, optical, and inertial approaches for estimating cardiac and respiratory activity, with peak-detection applied to the respective cardiac and respiratory frequency bands. Comparisons include ECG- and PPG-derived HR against the clinical reference, as well as individual RR estimates from ECG, PPG, chest acceleration, and abdominal acceleration, together with their combined estimate and corresponding reference measurements. **(D)** Schematic illustration of the motion-aware signal-processing framework, illustrating the use of integrated accelerometers for motion-artifact cancellation in recordings, subsequent physiological feature extraction, and multisource, complementary estimates for respiration. **(E)** Acoustic button recordings of chest sounds, and HR and RR estimates compared with those derived from ECG, PPG, and inertial signals. Images are computer-generated and do not represent a real individual.

**Figure 4.**
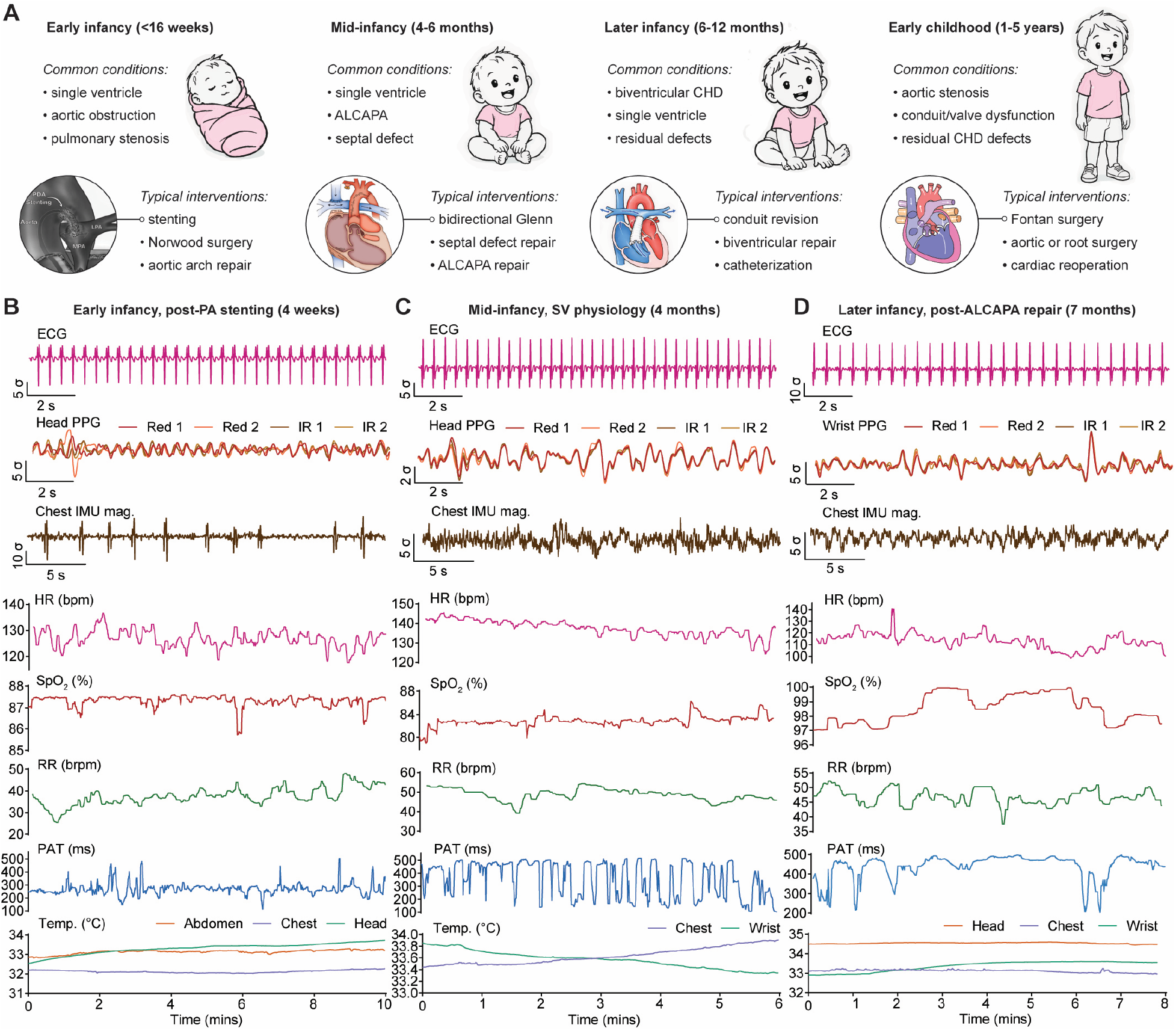
Patient-tailored button sensor configurations across pediatric patients with cardiac conditions in the CICU. **(A)** Schematic illustrations of representative age groups, cardiovascular conditions, and associated interventions commonly encountered in the pediatric cardiac intensive care unit (CICU), spanning early infancy through early childhood. **(B)** Simultaneous multimodal recordings from an infant following pulmonary artery stenting, with forehead and chest sensor placements for physiological measurements and derived vital-sign parameters. **(C)** Multimodal recordings from a patient in mid-infancy with single-ventricle physiology, derived from sensors mounted on the forehead, chest, and wrist. **(D)** Multimodal recordings from a patient in later infancy following surgical repair of anomalous left coronary artery arising from the pulmonary artery (ALCAPA), including oxygenation monitoring from the wrist.

A six-layer printed circuit board integrates power conditioning, an NIST-certified, high-accuracy digital temperature sensor, and a BLE system-on-chip with a dedicated sensing circuit (**Fig. 1a,b,d, S1, 2, 5, Table S1**). The ECG analog front-end (AFE) connects to two 8-mm electrodes spaced 25 mm center to center. A detachable lead with serpentine traces preserves this separation while accommodating the curvature of the chest and its natural movements. The PPG AFE uses two photodetectors (PDs) and red and infrared light-emitting diodes (LEDs) to acquire four independent optical signals that capture pulsatile changes in tissue blood volume through variations in light absorption and scattering. A contact voice-vibration microphone detects internal body sounds in the acoustic button. The ECG, PPG, and acoustic button sensors each incorporate a triaxial accelerometer. The dedicated inertial button sensor integrates a six-axis inertial measurement unit (IMU) comprising a triaxial accelerometer and a triaxial gyroscope to measure linear acceleration and angular velocity, respectively (**Fig. 1a, b, S1–3**).

The battery module consists of a rechargeable 3.7-V coin cell (9 × 9 mm after encapsulation in silicone) with a capacity of 6.5-mAh to support continuous ECG and PPG operation for 4.5 h and 3.5 h, respectively, to align with regular care schedules (e.g. feeding in the NICU or dressing changes in the CICU) (*30*, *31*). A magnetically coupled antenna offers an alternative, battery-free mode of operation enabled by wireless power transfer (**Fig. 1d, S6**).

A custom application enables real-time bedside visualization and simultaneous recording of physiological data streams from up to six button sensors. The software and cloud-based data infrastructure can support scalable data ingestion, processing, and management for ∼10^5^ devices, providing a foundation for large-scale, distributed physiological monitoring of particular interest in LMICs. The devices capture ECG and PPG waveforms at sampling rates of 512 and 128 Hz, respectively. Triaxial acceleration and angular velocity measurements involve sampling at 100 Hz. Acoustic and temperature data sample at 3.1 kHz and 8 Hz, respectively (**Fig. 1e,f**). Synchronized acquisition of essential physiological parameters for intensive care monitoring includes heart rate (HR), peripheral oxygen saturation (SpO₂), respiratory rate (RR), and temperature, along with additional derived physiological measures such as heart rate variability (HRV), forehead electrophysiological recordings, and pulse arrival time (PAT) as an approximate indicator of changes in blood pressure. The acoustic button sensor captures body sounds associated with cardiac activity, airway, and gastrointestinal function (**Fig. 1e,f**). For example, transient bursts of abdominal acoustic energy within the 300–600 Hz frequency band after feeding quantify bowel sound activity. Such measurements are particularly relevant as GI complications are common in preterm infants. The number and type of button sensors, along with their respective mounting sites, can be tailored according to patient needs.

### Multisite, multimodal physiological monitoring in preterm infants

The miniaturized dimensions of the button sensors are particularly relevant to extremely preterm infants, whose limited available skin area must accommodate multiple clinical interfaces. Studies in the NICU include measurements from 14 preterm infants, five of whom weigh 1,000 g or less (**Table S2**). Silicone tape or medical-grade double-sided adhesive secures each button sensor while covering less than 1 cm² of skin. A conductive gel provides electrical coupling between the ECG electrodes and the skin. For an extremely pre-term infant in **Fig. 2a**, chest ECG, forehead PPG, and abdominal acoustic button sensors record data simultaneously inside an incubator. Within the same 15-s interval, the ECG resolves individual QRS complexes, while the abdominal acoustic button sensor captures corresponding heart sounds. All four optical channels show modulations associated with respiratory activity, while the accelerometers on the chest and abdomen reveal related local movements.

Simultaneous multimodal recordings capture physiological changes and activity during feeding and caregiving in another pre-term infant (**Fig. 2b**). HR is generally 160–170 beats min⁻¹ during feeding and 145–155 beats min⁻¹ during caregiving. The SDNN and RR parameters rise and fall repeatedly during feeding but are relatively stable during caregiving. Brief bursts of sound and movement occur during both activities but are less prominent during caregiving.

In a selected 60-min comparison, HR and SDNN calculated from the button sensor recording closely matches those from the bedside reference. Both HR traces rise from approximately 130 to 175 beats min⁻¹ near minute 46 (**Fig. 2c**). Across 14 preterm infants and 26 hours of paired recordings, HR estimates from button sensor recordings demonstrate close agreement with reference three-lead ECG measurements, with a mean absolute error (MAE) of 1.76 beats min⁻¹ and a mean bias of −0.15 beats min⁻¹ (95% limits of agreement, −7.38 to 7.02 beats min⁻¹) (**Fig. S7**). ECG provides valid HR estimates for 89.4% of the total recording duration, and integrating complementary sensing modalities increases coverage to 99% (**Fig. S7**), as presented in the next section. In the 30-min respiratory comparison, the four-source RR estimate described in **Fig. 2c** captures the gradual changes in reference RR, with smaller excursions at several brief peaks and troughs. Both SpO₂ traces remain predominantly between 93% and 98%. The reference trace decreases to approximately 80% twice between minutes 23 and 27, while corresponding decreases in the button sensor recordings are shallower after IMU-informed adaptive filtering (**Fig. 3d**). Three 10-min recordings from infants of extreme pre-term (micro-preemie), early pre-term, and late pre-term illustrate differences in cardiorespiratory, SpO₂, and local skin temperature (**Fig. 2d**). In the early pre-term infant, the HR and HRV are higher and fluctuate during the first 2 min before stabilizing. The micro-preemie shows RR values frequently above 50 breaths min⁻¹, higher than those of more mature infants. In all cases, SpO₂ remains mostly above 95%, and skin temperatures at multiple sites remain relatively stable. The measurements fall within the expected physiological range for preterm infants (*32–34*). An example of extended, continuous multimodal vital-sign monitoring in another pre-term infant is presented in **Fig. S8**. These results demonstrate that simultaneous multimodal monitoring provides comprehensive, clinically relevant physiological information across gestational ages, including in extremely preterm infants.

### Measurements from diverse anatomical sites and redundancy in vital sign monitoring

These technologies also address needs for CICU patients, where surgical dressings, monitoring leads, and life-support equipment may restrict conventional sensing sites. Independent placement of each button offers alternative locations for measurement. The PPG button sensors acquire optical pulsatile waveforms from multiple sites accessible during intensive cardiorespiratory care in CICU patients with diverse medical conditions. Analysis of four red–infrared channel pairings generates ratio-of-ratios estimates (AC/DC) from the pulsatile (AC) and baseline (DC) PPG components, with median aggregation across pairings providing a continuous metric for SpO₂ estimation. Specific SpO₂ values use either patient-specific reference-based calibration or database-derived automatic calibration. The latter can support use in resource-limited environments, where reference monitors are not readily available. **Fig. 3a** compares SpO_2_ estimates from the PPG button sensor and the bedside reference monitor at the forehead, wrist, foot, fingertip, and palm, with each site-specific comparison involving a different patient. At the forehead, both traces decrease to ∼70% during the first minute and subsequently recover to ∼80%. At the fingertip, both remain predominantly between 80–85%, with several brief, pronounced decreases in the reference trace.

Simultaneous ECG button sensor recordings from the chest and abdomen of the same infant differ in amplitude and waveform shape, as expected, but yield consistent HR estimates that agree with the reference (**Fig. 3b**). A shoulder recording from another also resolves QRS complexes and produces HR consistent with the corresponding reference. The same ECG button sensor also acquires biopotential signals from the forehead, demonstrating its broader capability for electrophysiological monitoring and potential applications in tracking neural activity and brain development.

Multiple sensing modalities provide complementary estimates of HR and RR (**Fig. 3c**). HR estimates derived from the ECG and PPG button sensors agree with the reference three-lead ECG measurements and pulse-rate measurements from the palm- or foot-wrapped SpO_2_ sensors, respectively. RR estimates from ECG, PPG, and chest and abdominal acceleration signals, agree with one another and with reference RR measurements obtained using transthoracic impedance pneumography from the three-lead ECG system. Local acceleration data provide a motion reference for adaptive filtering of ECG and PPG signals before feature extraction (**Fig. 3d**). Furthermore, cardiac and airway sounds recorded by the acoustic button sensor provide complementary HR and RR estimates consistent with those from ECG, PPG, and accelerometer signals (**Fig. 3e**). Across all data collection durations, button sensor recordings maintain approximately 90% signal retention, comparable to the reference measurements.

### Patient-tailored multimodal monitoring across cardiac conditions in the CICU

CICU patients with complex cardiopulmonary and airway conditions require medical and surgical interventions to maintain adequate systemic perfusion and oxygenation. **Fig. 4a** outlines the common clinical context in the CICU from early infancy through early childhood. For these populations, continuous physiological monitoring helps detect clinical deterioration and guide treatment, including titration of vasoactive medications to support impaired circulatory system. Furthermore, postoperative patients frequently have surgical incisions, drains, and other medical devices that restrict conventional sensor placement, particularly over the chest. The small button sensor footprint supports positioning adjacent to surgical sites without interfering with care, an important requirement for safe and effective monitoring.

The present findings demonstrate the feasibility of flexible, multisite sensor placement and physiological monitoring across CICU patients with diverse ages, skin tones, anatomical constraints, and clinical conditions. Data collection in the CICU includes 14 patients with a mean age of 4 months (**Table S3**). The anatomy of each patient and clinical needs determine placement locations to accommodate postoperative dressings, existing monitoring leads, and life-support equipment without interfering with care. Three cases shown in **Fig. 4b–d** highlight the versatility of the miniature button sensors in monitoring across different cardiac conditions and stages of care.

In the case of a patient in early infancy with double outlet right ventricle and ventricular septal defect who underwent pulmonary artery stenting, button sensors on the forehead and chest capture ECG, PPG and acceleration data to resolve cardiac, optical, and motion waveforms; the motion signal even captures hiccupping events (**Fig. 4b**). During the 10-min interval shown, HR generally ranges from 120 to 135 beats min⁻¹, and SpO₂ remains near 87% apart from brief decreases, consistent with the patient’s underlying cardiac physiology. Independent placement of the ECG and PPG button sensors also allows the electrical-to-pulse interval to be examined at the forehead or wrist. The PAT corresponds to the interval from the R peak in the ECG waveform to the corresponding pulse peak in the PPG trace (**Fig. 4b–d**). For this infant and this time period, the PAT remains near 250 ms, with brief excursions in both directions.

In the case of another patient in mid-infancy with a partially repaired single-ventricle physiology, a PPG button sensor on the forehead records SpO₂ mostly below 85% as HR decreases from approximately 145 beats min⁻¹ to 130 beats min⁻¹ (**Fig. 4c**). These lower SpO₂ values are consistent with the patient’s partial repair via Glenn procedure (*35*).

For a patient in later infancy who underwent repair of an anomalous left coronary artery arising from the pulmonary artery (ALCAPA), a PPG button sensor on the wrist records SpO₂ of approximately 97–100%, consistent with the patient’s post-repair clinical status (**Fig. 4d**). Together, these cases illustrate monitoring across distinct cardiac conditions and treatment stages, with measurements consistent with each patient’s underlying physiology.

## Discussion

The miniaturized, modular button sensor platform presented here supports continuous, multimodal physiological monitoring tailored to the most vulnerable neonatal and pediatric populations, offering capabilities beyond those of conventional wired and existing wireless monitoring systems (**Table S4**). Four variants provide ECG, PPG, acoustic, and inertial sensing alongside skin-temperature monitoring, with each button sensor body occupying less than 1 cm² of skin-facing area. This small footprint supports flexible, multisite placement around surgical dressings and life-support interfaces when accessible skin is limited. Interchangeable power modules avoid the need to remove the sensing units from the skin, thereby reducing repeated adhesive manipulation and associated potential for skin disruption. Clinical studies in the NICU and CICU demonstrate the feasibility of simultaneous, multisite physiological monitoring of both standard vital signs and de novo measurements, across infants with different body sizes, ages, and clinical conditions. The reusability of the sensor and battery modules, the low consumable burden, and the compatibility with portable smart-device receivers collectively suggest a path to affordable, straightforward deployment in HICs and LMICs alike.

An important advantage of the technology is in the ability to capture complementary physiological signals through a time-synchronized network of button sensors. Conventional bedside monitoring relies on separate instruments for cardiac activity, SpO₂, temperature, and respiratory function, with limited integration of additional physiological measurements. In contrast, button sensors stream data to a common receiver for integrated visualization, storage, and processing. ECG and PPG synchronization to a fraction of a millisecond enables precise determination of PAT, providing a basis for investigating blood-pressure-related changes. Complementary measurements also support cross-modal consistency checks and identification of artifacts that may be difficult to distinguish using a single modality. Perhaps more important, these diverse data streams provide unique opportunities to investigate relationships among cardiovascular, respiratory, thermal, mechanical, and acoustic activity.

These capabilities have a particular clinical relevance for extremely preterm and very low-birth-weight infants, whose immature skin barriers, limited body surface areas, and extensive care requirements make minimizing adhesives, cables, and handling especially important. Flexible placement accommodates competing clinical needs, including use of the forehead or foot for the PPG button sensor when vascular access occupies other sites. Beyond physiological monitoring, the platform may potentially facilitate repositioning, feeding, and parent–infant contact by eliminating wired connections to bedside equipment. For example, maintaining continuous monitoring during transfers between an incubator and a parent’s chest can support kangaroo care while reducing the need to disconnect and reconnect monitoring equipment. This can decrease nursing workload and interruptions in care, while fewer visible wires may create a less intimidating environment for families.

With further development and clinical validation, the platform could support continuity of physiological monitoring from hospitalization to home, particularly for children with complex cardiac conditions who require prolonged surveillance after discharge (*36*). Such continuity may help inform discharge decisions and reduce dependence on extended hospitalization (*37*).

An important safety consideration is the potential risk of device detachment and ingestion. The small button sensor form factor is well suited to neonatal monitoring, particularly in extremely preterm infants cared for in incubators, where ingestion is less of a concern given their limited motor control and continuous clinical supervision. However, detachment and ingestion become greater concerns as reaching, grasping, and mouthing behaviors develop, particularly in older pediatric CICU patients (*38*, *39*). Potential design modifications include soft enclosures that increase the overall button sensor dimensions and incorporate bitterants to discourage mouthing, alongside real-time detachment alerts. These approaches require evaluation for safety and effectiveness in the intended patient populations.

Future modifications can include multi-lead ECG button sensors to record cardiac activity along additional measurement vectors. In addition, the current button sensors use individually packaged commercial components. Consolidating the associated functions into application-specific integrated circuit (ASIC) offers a path to further miniaturization. Research prototypes already combine ECG and PPG readouts, power management, and a BLE radio on one die at sub-milliwatt power (*40*). Design estimates suggest that such an ASIC could occupy ∼2 × 2 mm in the 180-nm lithography process. A system-in-package (SiP) incorporating the ASIC and decoupling capacitors could measure ∼3 × 3 mm and less than 1 mm thick, a five- to tenfold reduction in area excluding the power source. Beyond these technical improvements, longitudinal studies in larger, more diverse patient populations can assess measurement accuracy, reliability, durability through repeated reuse, and skin compatibility during extended wear, including intermittent kangaroo care sessions. Assessments of kangaroo care duration, nursing workload, clinical outcomes, and continuity of monitoring across care settings can establish whether the proposed practical benefits translate into improved care (*41*). Additionally, the ability of the platform to capture multimodal data in a standardized, time-synchronized format supports large-scale acquisition of physiological datasets for training and validating medical artificial intelligence models. These models offer opportunities to predict health trajectories and inform therapeutic interventions across diverse populations, including infants in LMICs who remain underrepresented in existing datasets. Together with immediate opportunities for routine use, these capabilities foreshadow significant potential to improve outcomes for the most vulnerable patients globally.

## Materials and Methods

### Fabrication and assembly of button sensors

Fabrication of four button sensor variants—the electrocardiography (ECG), photoplethysmography (PPG), acoustic, and dedicated inertial button sensors—employed a common assembly procedure. Design of the circuit schematics and board layouts used Fusion 360 (Autodesk, San Francisco, CA, USA). Submission of the corresponding Gerber files to a commercial manufacturer (PCBWay, China) enabled fabrication of multilayer flexible printed circuit boards (fPCBs). Construction of each device occurred on a six-layer fPCB comprising polyimide dielectric layers (25 µm) and finished copper layers (18 µm), with a nominal overall thickness of 0.3 mm. The boards featured an electroless nickel immersion gold (ENIG) finish with a nominal gold thickness of 1 µin; the smallest conductor width measured 0.06 mm. Board dimensions measured 10 × 8 mm² for the ECG and PPG button sensors and 8 × 8 mm² for the acoustic and inertial button sensors. Manufacturing of the fPCBs occurred in panels, with partially cut outlines and breakaway tabs that retained each board within its surrounding frame. Division of the panels into sections containing a single fPCB followed, and each fPCB remained attached to its frame throughout component assembly and initial functional testing to facilitate handling.

Mounting of components on the skin-facing surface began with stencil printing and hot-air reflow. Cutting of 75-µm Kapton HN polyimide film (Professional Plastics, Fullerton, CA, USA) into solder-paste stencils whose openings reproduced the pad patterns at full scale relied on a ProtoLaser U4 laser micromachining system (LPKF Laser & Electronics, Germany). Polyimide adhesive discs (Kapton, 12.7-mm diameter; Uline, Pleasant Prairie, WI, USA) secured individual fPCBs to glass slides. Manual alignment of the stencils with the exposed solder pads occurred under a stereo zoom microscope (SPZ-50, Aven Inc., Ann Arbor, MI, USA; 6.7–50× magnification). Deposition of eutectic Sn63/Pb37 solder paste (TS391AX; Chip Quik Inc., Canada; melting point, 183 °C) occurred by sweeping a glass slide across the stencil surface. Individual positioning of surface-mount components using fine-tip tweezers (12-000-122, Fisher Scientific, Pittsburgh, PA, USA) under microscopic guidance followed removal of the stencil. These parts included 01005- and 0201-package passive components, diodes, crystal oscillators, a BLE antenna, and integrated circuits (ICs), including ball-grid-array (BGA) packages used for the microcontroller, analog front-end, and sensing functions. A hot-air rework station (861DW, Quick Soldering Co., Ltd., China) enabled solder reflow with a temperature setpoint of 430 °C at the lowest airflow setting (level 1). Positioning of a 0.5-mm-diameter nozzle approximately 5 mm above the board for 10–20 s led to reflow of the deposited solder paste. Application of isopropyl alcohol (IPA; ≥99.5%, Sigma-Aldrich, St. Louis, MO, USA) removed residual flux used until no visible residue remained under microscopic inspection. Examination of each board checked for solder bridging, insufficient solder wetting, and component misalignment.

Assembly of the back (battery-facing) side employed a similar procedure but without a solder-paste stencil. Manual application of low-temperature solder paste (SMDLTLFP; Sn42/Bi57.6/Ag0.4; Chip Quik; melting point, 138 °C) to the exposed pads used a needle-tip tool. Components mounted on this side included 10-µH inductors, 10-µF capacitors, and optional 2.7- or 3.3-V supercapacitors, depending on the device configuration. A hot-air station performed reflow with a setpoint of 300 °C for 5–10 s, using the same nozzle distance and airflow setting described above. The lower melting temperature of the solder alloy reduced the risk of disrupting previously formed joints on the front side during secondary assembly. Flux removal, microscope inspection, and electrical short-circuit screening followed the reflow process. Installation of the magnetic connectors occurred only after initial functional verification to minimize their exposure to repeated thermal processing and to preserve access to the contact pads for electrical testing.

Initial functional testing relied on soldering of insulated wires (9564T1, McMaster-Carr, Elmhurst, IL, USA) to the positive and negative magnetic-contact pads to connect them through alligator clips to a programmable direct-current (DC) power supply (DPS-150, FNIRSI, China) operating at 3.7 V with a current limit of 500 mA. Wireless connection of each powered device through BLE to QDAQ, a custom data acquisition and visualization application developed using SwiftUI and CoreBluetooth (Apple Inc., Cupertino, CA, USA) for iOS-based computers, tablets, and smartphones, enabled data transfer. The application decoded incoming BLE packets and separated the transmitted data into individual sensing-modality streams based on their assigned stream identifiers. Functional verification required successful detection of BLE advertisements from the device, establishment of a wireless connection, and continuous reception of the expected sensing streams with qualitatively appropriate signal characteristics. Evaluation of signal responses followed from manual placement of the devices against the skin or application of mechanical stimulation with the devices on a flat surface, as appropriate for the sensing modality. For example, ECG recordings underwent inspection for recognizable cardiac waveforms. Devices satisfying these criteria proceeded to magnetic-connector assembly.

Following functional verification, removal of the temporary power leads exposed 1.8 × 1.8 mm² magnetic-contact pads on the back side of each fPCB. Individual positioning of nickel–copper–nickel (Ni–Cu–Ni)-coated neodymium–iron–boron (NdFeB) magnets (grade N52; diameter, 1.5 mm; height, 1 mm) on these pads allowed them to be bonded by reflow of low-temperature solder paste using the hot-air station at a 300 °C setpoint for 5–10 s. Limitation of cumulative heat exposure to less than 30 s per magnet minimized thermal demagnetization. Orientation of all magnets connected to the positive and negative supply pads positioned the magnetic pole facing outward. Orientation of the corresponding magnets on the detachable battery or ECG electrode module placed the complementary pole facing outward. The relative positions of the magnetic contacts also provided a visual indication of attachment orientation: the battery module remained entirely within the sensor outline when correctly aligned, whereas a 180° rotation produced a visibly offset configuration. The completed sensor unit had an overall thickness of approximately 1.5 mm. Subsequent connection of each assembled device to a rechargeable battery module through its magnetic contacts allowed for final functional verification using the same criteria as those applied during externally powered testing. This fabrication procedure produced at least 40 ECG units, 40 PPG units, 20 acoustic units, and 20 inertial units, with an overall manufacturing yield of approximately 90%.

### BLE antenna impedance matching

Integration of a 2.45-GHz ceramic chip antenna (AH168M245001-T, Taiyo Yuden, Japan) supported the Bluetooth communication link. Provision of impedance transformation to the nominal 50-Ω RF feed between the antenna and the nRF52840 transceiver used a three-element π matching circuit. Selection of microstrip geometry relied on the fPCB dielectric properties and layer arrangement, targeting a 50-Ω characteristic impedance according to the following relation:

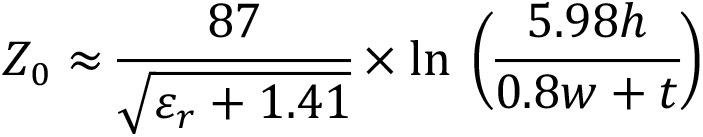

In this expression, *ε_r_*denotes the substrate relative permittivity, ℎis the dielectric thickness, *w*is the conductor width, and *t* is the copper thickness. Because adjacent tissue changes the electromagnetic loading of a wearable antenna, impedance characterization under tissue-mimicking conditions determined the antenna response. A vector network analyzer (VNA) enabled characterization of the antenna impedance, and determination of its resistive and reactive components followed from the Smith-chart representation. Selection of the three matching-element values from these impedance measurements and experimental adjustment reduced the reflection coefficient at 2.45 GHz.

### Device programming and electrical verification

Temporary attachment of insulated wires (9564T1, McMaster-Carr, Elmhurst, IL, USA) to the rear-side serial wire debug clock (SWDCLK), serial wire debug data (SWDIO), power supply (VDD), and ground (GND) pads enabled firmware loading. The leads provided a wired interface to an external computer through a J-Link BASE debug probe (Segger Microcontroller Systems, Germany). Programming of the nRF52840 BLE microcontroller (Nordic Semiconductor, Norway) used the firmware-flashing utility. After flashing, monitoring of power draw with a Nordic Power Profiler Kit II (nRF-PPK2) connected to the VDD and GND captured values of the current. Assessment of the measured current determined whether the assembled electronics operated as expected. Additional functional checks using QDAQ included confirmation of the reported supply voltage, reception of continuous biopotential, inertial, temperature, optical, and acoustic data where applicable, and verification of real-time sampling rates. After passage of these tests, removal of programming leads and cleaning of the exposed pads prepared the assembly. Mounting the remaining back-side components with the low-temperature solder process described above completed the two-sided assembly process.

### Fabrication of detachable battery modules and ECG electrodes

Each detachable battery module incorporated a single-layer fPCB adapter designed in Fusion 360 and manufactured by PCBWay. The adapter measured 6 × 6 mm², with a total thickness of 0.15 mm, a copper thickness of 35 µm, and an ENIG surface finish. Four circular solder pads (1.8 mm in diameter) occupied the top surface of the adapter. Two pads provided connections to the battery leads, while conductive traces routed the positive (V+) and GND terminals to the remaining two pads for magnetic power delivery. Low-temperature solder paste and hot-air reflow (300 °C setpoint; cumulative exposure <30 s per magnet), following the procedures described in the preceding section, bonded two NdFeB magnets to the output pads. The magnets featured polarities complementary to those of the corresponding power contacts on the button sensors to enable magnetic attachment. Two commercially available rechargeable lithium-polymer batteries supported different module configurations: LPM0840 (LiPo Battery Co., Ltd., China; nominal voltage, 3.7 V; capacity, 18 mAh; dimensions, 8 × 8 × 5 mm³) and GRP787820R1 (Grepow Co., Ltd., China; nominal voltage, 3.7 V; capacity, 6.5 mAh; dimensions, 8 × 8 × 2.3 mm³). Both batteries included preattached wire leads. Cyanoacrylate adhesive (Krazy Glue, Elmer’s Products, Inc., Westerville, OH, USA) bonded the bottom surface of each fPCB adapter to a flat face of the corresponding battery and cured at room temperature. The battery leads were then attached to the top surface of the adapter, trimmed to the required lengths, and soldered to the designated pads using a soldering station (FX-951, Hakko Corporation, Japan; tip temperature, 400 °C) and Sn60/Pb40 solder wire (0.38-mm diameter, five-core Ersin 370 flux; Harimatec Malaysia Sdn. Bhd., Malaysia). A digital multimeter operating in DC voltage mode measured the open-circuit voltage across the output magnets to verify electrical connection and polarity. For recharging, a custom magnetic charging fixture connected the battery modules through a pair of complementary NdFeB magnets to a commercial Micro-Lipo charger board (MCP73831-based; Adafruit, Industry City, NY, USA). Each assembled battery module underwent functional verification by magnetically connecting it to a button sensor and confirming the same wireless communication and sensing performance criteria described in the previous section.

Custom silicone molds encapsulated the detachable battery modules, providing electrical insulation while leaving the magnetic contacts exposed. Designs of rectangular mold masters measuring 9 × 9 × 6 mm³ or 9 × 9 × 3.5 mm³, corresponding to the two battery configurations, used SolidWorks (Dassault Systèmes SolidWorks Corp., Waltham, MA, USA). Fabrication of the masters relied on a fused deposition modeling (FDM) 3D printer (X1 Carbon, Bambu Lab, Shenzhen, China) with a matte polylactic acid filament (PLA Matte, 1.75-mm diameter, Bambu Lab) at a layer height of 0.08 mm, a nozzle diameter of 0.4 mm, and an infill density of 15%. A Cyanoacrylate adhesive secured each printed master to the bottom of a polystyrene Petri dish (90-mm diameter, 15-mm height). Coating with a mold-release agent (Ease Release 200, Smooth-On, Macungie, PA, USA) followed. After drying for 10 min, mixing of parts A and B of Mold Star 15 SLOW silicone elastomer (Smooth-On) at a 1:1 weight ratio used a planetary vacuum mixer (ARV-310, Thinky Corporation, Japan). Pouring the mixture into the Petri dish completely covered the master such that curing at room temperature for 8 h produced the resulting silicone negative mold for battery encapsulation.

Each encapsulation cycle began with coating the mold cavities with Ease Release 200 and drying for 10 min. Preparation of the encapsulant material involved combining parts A and B of Ecoflex 00-30 (Smooth-On) at a 1:1 weight ratio with 5 wt% added white silicone pigment (Silc Pig White, Smooth-On). Homogenization of the mixture by the planetary vacuum mixer yielded approximately 20 g of prepared elastomer sufficient to encapsulate six battery modules. Deposition of a small volume of the uncured mixture into each mold cavity using a wooden applicator stick, followed by curing in a laboratory oven (Isotemp, Fisherbrand, Fisher Scientific, Pittsburgh, PA, USA) at 60 °C for 5 min, formed the base layer. Positioning each battery module within its corresponding cavity, with the magnetic contacts facing upward, followed by addition of Ecoflex until the encapsulant reached the level of the exposed magnet faces completed the filling process. Removing excess material from the magnetic contacts ensured unobstructed access to the electrical connections. Manual removal of the encapsulated modules from the molds followed curing at 60 °C for 25 min. In some cases, gravitational settling during curing resulted in insufficient silicone coverage on the mold-facing surface of the battery. Application of an additional layer of Ecoflex to the affected regions using a wooden applicator stick and curing at 60 °C for 20 min or at room temperature for more than 4 h corrected these modules. A razor blade or small scissors removed excess silicone along the module edges. The nominal dimensions of the completed battery modules were 9 × 9 × 6 mm³ or 9 × 9 × 3.5 mm³, depending on battery capacity. Confirmation of electrical functionality after encapsulation by reconnecting each module to a button sensor verified successful power delivery and device operation. This fabrication process yielded 50 rechargeable battery modules.

Each custom ECG electrode assembly incorporated a single-layer fPCB designed in Fusion 360 and manufactured by PCBWay, with a total thickness of 0.11 mm, an 18-µm copper thickness, and an ENIG surface finish. The layout consisted of two circular electrodes (8-mm diameter, 25-mm center-to-center spacing) connected through serpentine interconnects that accommodated deformation during chest movement. Two NdFeB magnets mounted on centrally located contact pads provided detachable electrical connections to the ECG button sensor, with each magnet electrically connected to one electrode. Attachment of these magnets used the low-temperature solder paste and hot-air reflow conditions described in the button sensor fabrication procedure, maintaining the same cumulative heat-exposure limit to minimize demagnetization. The magnetic polarities complemented those of the corresponding ECG contacts on the sensor, enabling detachable attachment of the electrode assembly.

### Device protection and encapsulation

Two encapsulation strategies provided mechanical protection and electrical insulation for the button sensors. The primary approach combined an opaque black epoxy coating on the front (skin-facing) side with a transparent ultraviolet (UV)-curable adhesive coating on the back (battery-facing) side. An alternative approach employed silicone elastomer to encapsulate the entire device, exclusively for a subset of ECG and inertial button sensors intended for clinical testing at sites where the study protocol permitted silicone encapsulation. All remaining sensors followed the epoxy-based procedure. The PPG sensors exclusively employed black epoxy encapsulation to provide optical isolation between the light-emitting diodes (LEDs) and photodiodes, suppress direct optical crosstalk, and reduce interference from ambient illumination. This approach also satisfied the encapsulation requirements of the participating clinical sites.

For epoxy encapsulation, double-sided polyimide adhesive tape (Kapton, 12.7 mm; Uline, Pleasant Prairie, WI, USA) secured individual sensors to glass microscope slides (75 × 25 mm²), with the front side facing upward to facilitate precise coating under microscopic guidance. The encapsulant consisted of a two-part opaque black epoxy (EP62-1LPSP, Master Bond Inc., Hackensack, NJ, USA). A micropipette (500 µL; Eppendorf, Germany) dispensed components A and B at a 4:1 volume ratio, followed by manual mixing with an applicator stick until the mixture reached a uniform color. The preparation omitted vacuum degassing. Each approximately 1-mL batch provided a working time of 12–24 h and sufficient material to encapsulate at least seven devices. Under the stereo zoom microscope described in the device assembly procedure, curved-tip electrostatic discharge (ESD)-safe tweezers (ESD-15; DigiKey) distributed the epoxy across the front surface of the fPCB and along its perimeter, forming a conformal coating with a thickness approximately matching the height of the tallest electronic component. For the PPG button sensors, selective epoxy application preserved the optical windows over the LEDs and photodiodes, allowing light emission and detection through the exposed regions while maintaining an opaque barrier between the optical components. Thermal curing in the laboratory oven described previously at 75 °C for 4 h, or curing at room temperature for at least 12 h, solidified the epoxy coating.

After front-side encapsulation, repositioning each sensor with the back side facing upward exposed the remaining electronic components and fPCB surfaces for coating with a transparent optical adhesive (NOA 63, Norland Products Inc., Jamesburg, NJ, USA). Fine-tip tweezers distributed the adhesive across the exposed surfaces while maintaining its height below the upper faces of the magnetic connectors to preserve direct electrical contact with the detachable battery and electrode modules. Exposure to UV illumination (375 & 405 nm) for 1 h in a curing chamber (MultiCore 180 3UD2P, XYZprinting, Taiwan) completed the back-side encapsulation.

For silicone encapsulation, custom negative molds provided cavities matching the geometries of the corresponding sensor variants. The mold fabrication process followed the same SolidWorks design, PLA 3D printing, and Mold Star 15 SLOW casting procedures described for battery encapsulation. The encapsulant consisted of Ecoflex 00-30 mixed with 5 wt% white silicone pigment, using the same mixing procedure and equipment described previously. Depositing a thin layer of uncured Ecoflex into each mold cavity, followed by heating at 60 °C for 5 min, formed a partially cured base layer. Each sensor then occupied an individual cavity with its front side facing downward. Additional Ecoflex filled the remaining cavity volume until the encapsulant reached the upper surfaces of the magnetic connectors. Removal of excess silicone from the magnet faces maintained exposed electrical contacts for subsequent attachment of the battery and electrode modules. Curing at 60 °C for 25 min solidified the encapsulant, after which manual demolding and trimming removed the excess silicone along the device edges. The resulting silicone coating over the front surface of the fPCB measured less than 2 mm in thickness.

Following encapsulation, each sensor underwent functional verification using the same criteria established during device fabrication, including successful BLE advertisement detection and connection through QDAQ, continuous acquisition of the expected sensing streams, and confirmation of qualitatively appropriate signal characteristics. The epoxy-encapsulated ECG and PPG button sensors retained lateral dimensions of 10 × 8 mm², while the acoustic and inertial button sensors measured 8 × 8 mm²; all four variants had a final thickness of approximately 1.7 mm. The silicone-encapsulated ECG button sensors measured 12 × 10 × 3 mm³, whereas the inertial sensors measured 10 × 10 × 3 mm³, corresponding to their respective mold cavity geometries.

### Signal validation and quality control

All button sensors underwent functional validation after encapsulation and attachment of the rechargeable battery module, before deployment in clinical studies. QDAQ enabled real-time visualization and recording of the transmitted sensing streams, with raw data stored in Apache Parquet format for subsequent analysis using Python 3.12 (Python Software Foundation, Wilmington, DE, USA). The validation protocol combined modality-specific benchtop characterization with on-body verification, where applicable, to assess signal integrity, sensor functionality, and wireless data acquisition. Units that failed any applicable validation criterion led to their exclusion from clinical deployment. An adult investigator served as the participant for on-body verification, with informed consent and recording durations of 10 min per test.

#### ECG validation

The ECG signal path was examined by feeding a controlled input through the detachable electrode lead magnetically joining to an ECG button sensor. Insulated wires (9564T1, McMaster-Carr) connected the lead electrodes to an external stimulus. A smartphone waveform-generator application (Sonic, VonBruno LLC, Shexaminedoreline, WA, USA), coupled through a Lightning-to-3.5-mm audio adapter and alligator clips, supplied sinusoids at nominal frequencies of 0.1, 0.5, 1, 2, and 5 Hz. Changing the output volume of the phone varied the nominal signal amplitude from 100 to 10,000 µV peak-to-peak. QDAQ recorded the ECG signal (stream 68) to identify signal loss, noise, saturation, baseline drift, and attenuation across frequencies. A commercial 12-lead ECG signal simulator (SECG1203, Beijing Pagebei Technology Co., Ltd., China) supplied synthetic cardiac waveforms for morphology testing. Signal-to-noise ratio was defined as SNR = 20 log₁₀(Vsignal,RMS/Vnoise,RMS), where Vsignal,RMS is the root-mean-square amplitude of the recovered sinusoid and Vnoise,RMS is that of the remaining noise. The proposed quantitative pass threshold was SNR ≥20 dB for calibrated 500–5,000-µV peak-to-peak stimuli.

Attaching the sensor unit and its ECG lead to the chest of a seated adult confirmed operation on the body. Spectra 360 conductive gel (Parker Laboratories, Fairfield, NJ, USA) provided skin contact at the electrodes, and Mepitac soft silicone medical tape (Mölnlycke Health Care, Sweden) held the assembly in place. ECG data streamed wirelessly with the battery-powered sensor mounted on the skin. Recordings were reviewed for uninterrupted signal acquisition, a stable baseline, and identifiable cardiac complexes, including QRS morphology. This test also checked the functionality of the detachable electrode-to-sensor interface after encapsulation.

#### PPG validation

Each PPG button sensor underwent optical verification against a phantom positioned over the exposed LED and photodiode windows (polyurethane-based optical phantoms, BIOMIMIC™, Canada). The optical configuration provided four PPG readout channels, comprising two red-light and two infrared-light measurements acquired through the two photodiodes. The optical AFE operated with an LED drive current of 30 mA, a nominal pulse duration of 100 µs, and a sampling rate of 128 Hz. Recording the four channels against the phantom established reference optical intensity levels for subsequent channel-specific DC normalization during SpO₂ signal processing.

For on-body verification, Mepitac secured each battery-powered PPG button sensor to the pad of the index finger, leaving the optical windows unobstructed under ambient room illumination. All four channels underwent visual inspection for clear, periodic pulsatile waveforms, consistent cardiac periodicity, and adequate signal amplitude without saturation or prolonged signal loss. Successful acquisition across both red and infrared channels confirmed functional optical transmission and detection following encapsulation.

#### Microphone validation

Each battery-powered acoustic button sensor underwent acoustic stimulation using a speaker playing audio containing a range of frequencies under two coupling conditions. In the first condition, the sensor remained in free air approximately 0.5 m from the speaker, without direct mechanical contact. In the second condition, the sensor contacted the same supporting surface as the speaker, allowing mechanical vibrations to propagate through the shared structure. The acoustic stream (stream 50) provided continuous recordings under both conditions. Comparison of the resulting waveforms and frequency content assessed the sensor’s relative sensitivity to airborne sound and contact-transmitted vibration. The qualitative acceptance criterion required no stimulus-correlated response during free-air exposure and a clear, reproducible response during mechanical coupling, indicating preferential sensitivity to structure-borne vibration.

#### Inertial sensor validation

Evaluation of accelerometer functionality used an electrodynamic mini-shaker (Type 4810, Brüel & Kjær, Nærum, Denmark) driven by a power amplifier (Type 2706, Brüel & Kjær) and an arbitrary waveform generator (DG1022Z, RIGOL Technologies Co., Ltd., Suzhou, China). The waveform generator supplied programmable excitation signals to the power amplifier, which drove the mini-shaker to produce controlled mechanical vibrations. Mounting of each sensor involved three successive orientations, aligning its x-, y-, and z-axes individually with the shaker’s single direction of motion. Recording of acceleration signals (stream 48) used QDAQ to assess axis-specific responses to the applied vibrations. For dedicated six-axis inertial button sensors, separate evaluations of gyroscope functionality relied on a custom-built, servo-motor-driven rotation platform that rotated the units about each of the three axes. Recordings of corresponding angular-rate signals (stream 47) allowed assessment of their directional consistency and temporal correspondence with the applied rotations.

#### Temperature validation

Evaluation of the accuracy of temperature measurements and resolution involved monitoring the natural cooling of phosphate-buffered saline (PBS) from 50 °C to room temperature (∼21 °C). Heating of the PBS solution used a temperature-controlled hot plate (EchoTherm HP60, Torrey Pines Scientific, Carlsbad, CA, USA). A NIST-traceable platinum resistance temperature detector (RTD) thermometer (MA-356, Gilson Company, Inc., Lewis Center, OH, USA) served as the reference instrument. Positioning the temperature sensor and reference probe in close proximity minimized differences in their local thermal environments. Continuous recording of temperature readings occurred as the PBS solution cooled naturally, via the wireless sensor (stream 19) in QDAQ, for comparison with the corresponding reference measurements. Quantification of the temperature accuracy involved calculating the mean absolute error (MAE) and performing linear regression between the sensor and reference. Assessment of temperature resolution involved examination of the smallest distinguishable changes in the sensor readings and their consistency with the reference temperature.

### Inductive wireless power delivery

The wireless power transfer (WPT) system operated at 6.78 MHz within the industrial, scientific, and medical (ISM) frequency band, using resonant inductive coupling to deliver power to the devices. A single-turn transmitting loop positioned around the neonatal intensive care unit (NICU) incubator was driven by a radiofrequency power source (Evaluation Kit v2.2b, Etherdyne Technologies Inc., Santa Clara, CA, USA) incorporating a Class-E power amplifier and an automatic impedance-tuning circuit. Within a supported reactance interval of approximately 13– 35 Ω, the driver compensated for changes in loop geometry and nearby electromagnetic loading to maintain a loop current of 4.3 A.

### Embedded firmware development

Custom firmware for the button sensors was implemented in Rust and deployed on the nRF52840 system-on-chip (SoC; Nordic Semiconductor, Trondheim, Norway), which integrates an ARM Cortex-M4F processor and a BLE radio. The software architecture combined the Embassy asynchronous embedded framework with Nordic’s S140 SoftDevice (v7.3.0) to coordinate concurrent sensor acquisition, data processing, and wireless communication without a conventional real-time operating system. The firmware comprised three main components: a bootloader supporting system initialization and firmware updates, the SoftDevice managing BLE protocol services, and an application layer responsible for sensor control, signal processing, and data transmission. These components incorporate separate flash memory regions, with linker configurations accommodating the SoftDevice’s memory allocation and interrupt priority requirements.

The application involved independent functional modules corresponding to the supported sensing modalities, including electrophysiology, inertial motion, optical sensing, temperature, and acoustic measurements. Within each module, acquisition, processing, and communication functions distributed across asynchronous tasks according to their timing requirements. Interrupt-driven, high-priority executors handled time-sensitive peripheral operations, including analog-to-digital conversion through the successive approximation analog-to-digital converter (SAADC) and sensor communication over serial peripheral interface (SPI) and inter-integrated circuit (I²C) buses. Computational operations, including digital filtering, decimation, data buffering, and preparation of BLE transmission packets, were assigned to lower-priority tasks. Bounded asynchronous channels coordinated data transfer between these execution contexts while limiting buffer occupancy and minimizing blocking operations. Where supported by the hardware peripherals, EasyDMA facilitated direct transfers between peripheral registers and memory with reduced processor intervention. Lower-priority application tasks remained preemptible by time-critical interrupts, while the SoftDevice managed BLE communication using reserved interrupt priorities. This organization separated acquisition timing from subsequent signal processing and transmission, allowing multiple sensing modalities to operate concurrently.

Firmware compilation used a version-pinned Rust toolchain (nightly-2024-06-12) targeting the thumbv7em-none-eabihf architecture, corresponding to the hardware floating-point capabilities of the nRF52840. Executable binary and Intel HEX files were generated using configurations specific to each sensor variant. The Serial Wire Debug (SWD) interface and over-the-air (OTA) device firmware update (DFU) functionality supported firmware installation and updates. Automated compilation and lint checks identified build errors and maintained consistency across firmware variants. Together, these implementation choices provided a modular software framework for coordinating multimodal sensing, local processing, and wireless data transmission under the timing, memory, and power constraints of the miniature devices.

### Graphical user interface and cloud data infrastructure

The custom data acquisition and visualization application, QDAQ, mentioned previously for Apple iOS devices supported simultaneous wireless communication, real-time monitoring, and data recording from multiple sensors. The application integrated SwiftUI and CoreBluetooth with a Rust-based processing library to separate user interface management from computationally intensive data processing. Swift handled device discovery, BLE connection management, user interaction, waveform visualization, local storage, and network communication, while Rust performed signal aggregation, temporal alignment across sensing modalities, data indexing, and numerical analysis. The Rust library was statically compiled and integrated into the iOS application through a foreign function interface (FFI). During compilation, cbindgen generated C-compatible header files from the Rust interfaces, subsequently exposed to Swift through an Xcode bridging header.

To accommodate continuous acquisition from multiple sensors, QDAQ employed a multithreaded architecture that distributed BLE communication, signal processing, visualization, and data storage across dedicated execution queues. CoreBluetooth operated on a separate dispatch queue, and incoming packets were routed to device-specific processing queues following identification of their originating sensors. Each connected device maintained independent queues for real-time data ingestion and persistent storage, allowing packet ordering, modality synchronization, and signal analysis to proceed without interference from other devices. The Rust library performed computationally demanding operations, including Fourier-transform-based spectrogram analysis, signal aggregation, and data indexing, outside the main user interface thread. Processed results were returned to the main thread only when necessary to update displayed waveforms and interactive controls. Additional asynchronous queues handled event logging, chart preparation, disk operations, and network transfers, minimizing interruptions to continuous acquisition. Recorded physiological data were stored locally in Apache Parquet format to enable efficient compression, data retrieval, and subsequent analysis.

A cloud-based infrastructure extended the capabilities of QDAQ to remote monitoring and long-term archival. A Mac Studio workstation (M1 Ultra SoC, 128 GB unified memory; Apple Inc., Cupertino, CA, USA) served as the central processing and aggregation node, receiving data uploaded from QDAQ in near real time. The acquired datasets were organized and indexed locally before archival in Amazon Simple Storage Service (Amazon S3; Amazon Web Services, Inc., Seattle, WA, USA). Hierarchical key prefixes stored objects based on user identifiers (UID), device identifiers (DID), and acquisition timestamps to facilitate data retrieval and management. Grafana dashboards (Grafana Labs, New York, NY, USA) enabled remote visualization of physiological recordings and experimental status. Periodic heartbeat synchronization at 500-ms intervals supported temporal alignment across simultaneously operating devices, using QDAQ to associate device timing with Coordinated Universal Time (UTC). This integrated infrastructure supported continuous multimodal acquisition, concurrent signal processing, remote monitoring, and long-term storage of physiological recordings.

### Clinical study

Clinical studies took place in the NICU at Montreal Children’s Hospital (Montreal, QC, Canada) and the CICU at Ann & Robert H. Lurie Children’s Hospital of Chicago (Chicago, IL, USA), under protocols approved by the respective institutional research ethics boards. Written informed consent from a parent or legal guardian preceded enrollment and data collection for each participant. The eligible study population included NICU patients born at gestational-age 23 5/7 to 29 4/7 weeks and corrected postnatal-age 24 1/7 weeks to 33 4/7 weeks at enrollment, as well as CICU patients aged 0 to 5 years old receiving complex cardiorespiratory intensive care. The present studies included 14 NICU and 14 CICU patients. All clinical deployments employed epoxy-encapsulated sensor units. On the day preceding each recording session, connection to a fully charged battery module and verification of wireless communication and sensing functionality confirmed that each sensor met the quality-control criteria described previously.

Device placement involved the following procedure. First, sterile 70% isopropyl alcohol preparation pads (McKesson Medical-Surgical, Irving, TX, USA) cleaned the external surfaces of the sensor and battery modules. Next, a 15 × 3 mm² strip of soft silicone medical tape (Mepitac, Mölnlycke Health Care, Gothenburg, Sweden) secured the sensor to the patient, leaving the magnetic contacts exposed for subsequent attachment of the battery module. Before placement, each assembled device established a BLE connection with QDAQ running on a bedside tablet (iPad mini, Apple Inc.; iPadOS 27).

The number of button sensors ranged from one to three per participant, depending on the available skin surface area, clinical condition, and study requirements. Patient positioning and clinical access requirements guided the placement of the ECG sensors on the chest, shoulder, or abdomen. Conductive gel (Spectra 360) on both electrodes of the detachable ECG lead established electrical contact with the skin. The PPG sensor placement sites included the forehead, wrist, fingertip, palm, and foot. The optical windows faced the skin and maintained direct, unobstructed contact with the measurement site. The acoustic sensors recorded acoustical signals from the chest or abdomen. The present study did not include clinical testing of the dedicated inertial sensors.

QDAQ simultaneously recorded the available sensing streams on a bedside tablet within BLE range of all deployed sensors. Each recording session lasted 10–120 min, depending on the clinical protocol and patient condition. The parent or legal guardian retained the right to withdraw participation at any time, and clinical considerations could prompt immediate termination of recording. Clinical personnel supervised all study procedures, including sensor placement and removal and accounting for all sensors, batteries, electrodes, and adhesives, while prioritizing clinical care throughout each session.

After each session, removal of the sensor assemblies enabled inspection of the underlying skin for erythema, irritation, or other visible reactions. Visual observations and photographs documented skin conditions at the attachment sites with consent. Used adhesive tape and detachable ECG electrode assemblies were discarded after each participant to minimize cross-contamination. Cleaning the reusable sensor and battery modules with 70% isopropyl alcohol preparation pads prepared the devices for subsequent use.

To comply with the patient confidentiality requirements of the preprint server, individual patient ages are reported using broad age categories rather than exact chronological or gestational ages.

### Data processing and vital sign analysis for physiological signals

All data processing and analysis involved operations performed offline in Python 3.12.

#### ECG preprocessing

We analyzed ECG recordings sampled at 512 Hz. We mean-centered each signal and applied an acausal third-order Butterworth band-pass filter from 5 to 20 Hz in zero-phase mode. We detected R peaks using a median absolute deviation (MAD)-based amplitude threshold of 4.0 robust standard deviations and a minimum peak distance of 0.25 s. We calculated beat-to-beat RR intervals from consecutive R-peak times.

#### HR and HRV calculations

We excluded RR intervals outside the accepted range or showing marked deviations from the local median or adjacent intervals. We calculated heart rate (HR) as 60 divided by each retained RR interval in seconds. For heart-rate variability (HRV) analysis, we also excluded intervals adjacent to rejected intervals. We calculated time-domain HRV in 60-s rolling windows advanced every 5 s and excluded windows containing insufficient valid intervals. We reported mean RR, mean HR, the standard deviation of normal-to-normal intervals (SDNN), the root mean square of successive differences (RMSSD), and the percentage of successive intervals differing by more than 50 ms (pNN50).

#### PPG preprocessing

We analyzed each photoplethysmography (PPG) channel at a sampling rate of 128 Hz. The PPG stream contained two red and two infrared channels. We averaged the paired red channels and paired infrared channels separately when a combined waveform was required. We isolated the pulsatile AC component using an acausal third-order Butterworth band-pass filter from 0.5 to 5.0 Hz in zero-phase mode and estimated the slowly varying DC component using a centered 2-s moving average.

#### SpO₂ calculation

We separated each raw PPG channel into pulsatile AC and slowly varying DC components. We obtained the AC component using a third-order, zero-phase Butterworth band-pass filter from 0.5 to 5 Hz and estimated the DC component using a centered 2-s moving mean of the unfiltered signal. In 8-s rolling windows advanced every 1 s, we quantified AC amplitude using the standard deviation of the filtered AC signal and calculated the DC level using the mean of the DC signal. We treated channels c1 and c2 as red wavelengths and channels c3 and c4 as infrared wavelengths, producing four red–infrared channel pairings. For each pairing, we calculated a ratio of ratios by dividing the red AC/DC ratio by the infrared AC/DC ratio. We excluded ratios outside 0.01–6.0. We used reference-based or database-based calibration to convert ratio-derived signals to SpO₂. For reference-based calibration, we used an Ax + B linear mapping. We fitted A to match the overall amplitude and dynamic range of the ratio-derived changes to those of the corresponding reference SpO₂ signal. We then fitted B using the average reference value so that the mean calibrated device SpO₂ matched the mean clinical-reference SpO₂ during the recording. We determined A and B separately for each patient and sensor placement and recalculated them when the sensor was repositioned or reapplied. We combined the four calibrated channel-pair estimates using their median. We linearly interpolated internal gaps of up to 5 s, median-smoothed the resulting trace over a centered 5-s window and constrained final values to 50–100%. For database calibration, we averaged channels at each wavelength, median-smoothed the ratio over a centered 5-s window and calibrated its deviations from the recording median using a learned slope and PPG-derived baseline. Patient-held-out comparisons with reference-calibrated device estimates yielded a mean patient-level MAE of 1.25 percentage points and bias of −0.52 percentage points. We constrained both outputs to 50–100% and retained a relative index when no calibration was available.

#### IMU preprocessing and movement calculation

We analyzed tri-axial inertial measurement unit (IMU) data sampled at 100 Hz. We converted the acceleration measurements into numeric x-, y-, and z-axis traces. We calculated the orientation-independent acceleration magnitude as the Euclidean norm of the three axes and used it as the primary measure of movement intensity.

#### ECG-derived respiratory rate

We applied an acausal third-order Butterworth band-pass filter from 5 to 40 Hz to the ECG signal in zero-phase mode. We detected R peaks in both signal polarities using a prominence threshold equal to 50% of the MAD-based robust standard deviation and a minimum peak distance of 0.25 s. We selected the polarity that produced the largest number and most regular set of physiologically plausible intervals. We robustly standardized the R-wave amplitudes, interpolated them to 10 Hz to form an ECG-derived respiration signal, and filtered the resulting signal from 0.20 to 1.50 Hz.

#### PPG-derived respiratory rate

We applied an acausal third-order Butterworth band-pass filter from 0.7 to 5.0 Hz to each PPG channel in zero-phase mode. We detected pulse peaks using a MAD-based prominence criterion and selected the channel and polarity according to the number and regularity of valid pulse intervals. After excluding amplitude outliers, we resampled the pulse amplitudes to 10 Hz to form a respiratory envelope. We filtered this envelope from 0.15 to 1.20 Hz using the same filter design. We detected positive respiratory peaks using a MAD-based prominence criterion and a minimum peak-distance constraint to suppress duplicate detections. We calculated respiratory rate from successive peak intervals, summarized valid estimates using the median in 40-s rolling windows advanced every 1 s, and applied 8-s median smoothing.

#### IMU-derived respiratory rate

We used the resultant acceleration magnitude as the respiratory-motion signal and applied an acausal third-order Butterworth band-pass filter from 0.20 to 1.50 Hz in zero-phase mode.

#### Respiratory peak detection and rate calculation

For ECG- and IMU-derived respiration signals, we detected both positive and negative peaks using a prominence threshold equal to 20% of the MAD-based robust standard deviation and a minimum peak-distance constraint to suppress duplicate detections. We selected peak polarity according to the number and regularity of valid respiratory intervals. We calculated respiratory rate as 60 divided by each successive peak interval in seconds and excluded values outside the accepted range. We summarized valid rates using the median in 30-s rolling windows advanced every 1 s and then applied 5-s median smoothing.

#### Microphone preprocessing and bowel-sound candidate detection

We analyzed abdominal microphone signals sampled at approximately 3.1 kHz. We performed short-time spectral analysis from 80 to 1000 Hz. We identified bowel-sound candidates as transient energy increases within the 300–600 Hz band that formed locally prominent, narrow spectral ridges relative to neighboring frequencies. We merged consecutive candidate frames into individual events and retained the start time, end time, and duration of each event.

#### Body temperature

We analyzed body-temperature data sampled at 8 Hz. We converted temperature streams from the ECG (chest), PPG (head), acoustic (peripheral), and inertial (peripheral) button sensors from millidegrees to degrees Celsius. We treated nonfinite observations and out-of-range temperatures as artifacts. For each location, we resampled the cleaned data to 1 Hz by averaging all observations within each 1-s interval. We left intervals without observations missing and did not interpolate across acquisition gaps. We synchronized the location-specific series on a common time base and calculated head-minus-chest and peripheral-minus-chest temperature differences for quality-control assessment.

#### EEG preprocessing and spectral analysis

We analyzed scalp electroencephalogram (EEG) signals sampled at 512 Hz. We identified pointwise artifacts using z-score denoising and marked samples exceeding 10 standard deviations from the recording mean as missing. We separated the signals into delta (0.5–4 Hz), theta (6–10 Hz), alpha (8–12 Hz), and beta (12–20 Hz) bands using acausal fourth-order Butterworth band-pass filters in zero-phase mode. We calculated band-amplitude envelopes using the Hilbert transform and smoothed them with a 0.5-s moving average. We calculated band-power time series by squaring the amplitude envelopes. We standardized the filtered signals and amplitude envelopes to recording-level z-scores. We estimated power spectral density using Welch’s method with 4-s Hann windows and 50% overlap.

#### Pulse arrival time (PAT)

We band-pass filtered the ECG and PPG signals and detected ECG R peaks and PPG pulse-peak points. We approximated each PPG peak as the trough immediately preceding the systolic upstroke. We paired each valid ECG R peak with the first unused PPG peak occurring 80–550 ms later and calculated PAT as the interval between the two fiducial points. We excluded pairs outside this range and pairs associated with rejected RR intervals. We summarized beat-level PAT values using a centered 5-s rolling median evaluated at 0.5-s intervals.

#### Reference signal comparison

We compared device-derived HR, HRV, SpO₂, and respiratory-rate measures with the corresponding clinical-monitor outputs. We assessed agreement using the mean device-minus-reference difference, mean absolute error, root mean square error, Pearson and Spearman correlations, linear regression, and Bland–Altman analysis with 95% limits of agreement. For each comparison, we excluded missing values on a pairwise basis.

## Data Availability

All data produced in the present study are available upon reasonable request to the authors

## Author contributions

Conceptualization: XL, YW, GMS, JAR

Methodology: XL, YW, GW, HH, CCF, GMS, JAR

Investigation: XL, YW, GW, PF, SC, AEX, VYC, XJ, DF, PL, AM, HLS, LRW, SS, JT, AK, KYA, RSL, YMG, MMS, CCF, GMS, JAR

Visualization: XL, YW, GW, SC, AEX, VYC, MZ

Formal analysis: XL, GW, JT, AK

Software: YW, JT, AK

Validation: XL, YW, GW, PF, SC, AEX, VYC, XJ, DF, PL, AM, HLS, LRW, SS, KYA, RSL, YMG, MMS, CCF, GMS

Funding acquisition: ARB, SX, CCF, GMS, JAR

Supervision: KYA, MMS, CCF, GMS, JAR

Writing – original draft: XL, YW, GW, PF, MW, JAR

Writing – review & editing: XL, YW, GW, PF, MW, SX, CCF, GMS, JAR

