## Supplemental for "Millimeter-scale wireless bioelectronic sensor networks for neonatal and pediatric intensive care"

*Corresponding author. Email: CCFoster@luriechildrens.org (C.C.F.); guilherme.santanna@mcgill.ca (G.M.S.); jrogers@northwestern.edu (J.A.R.)

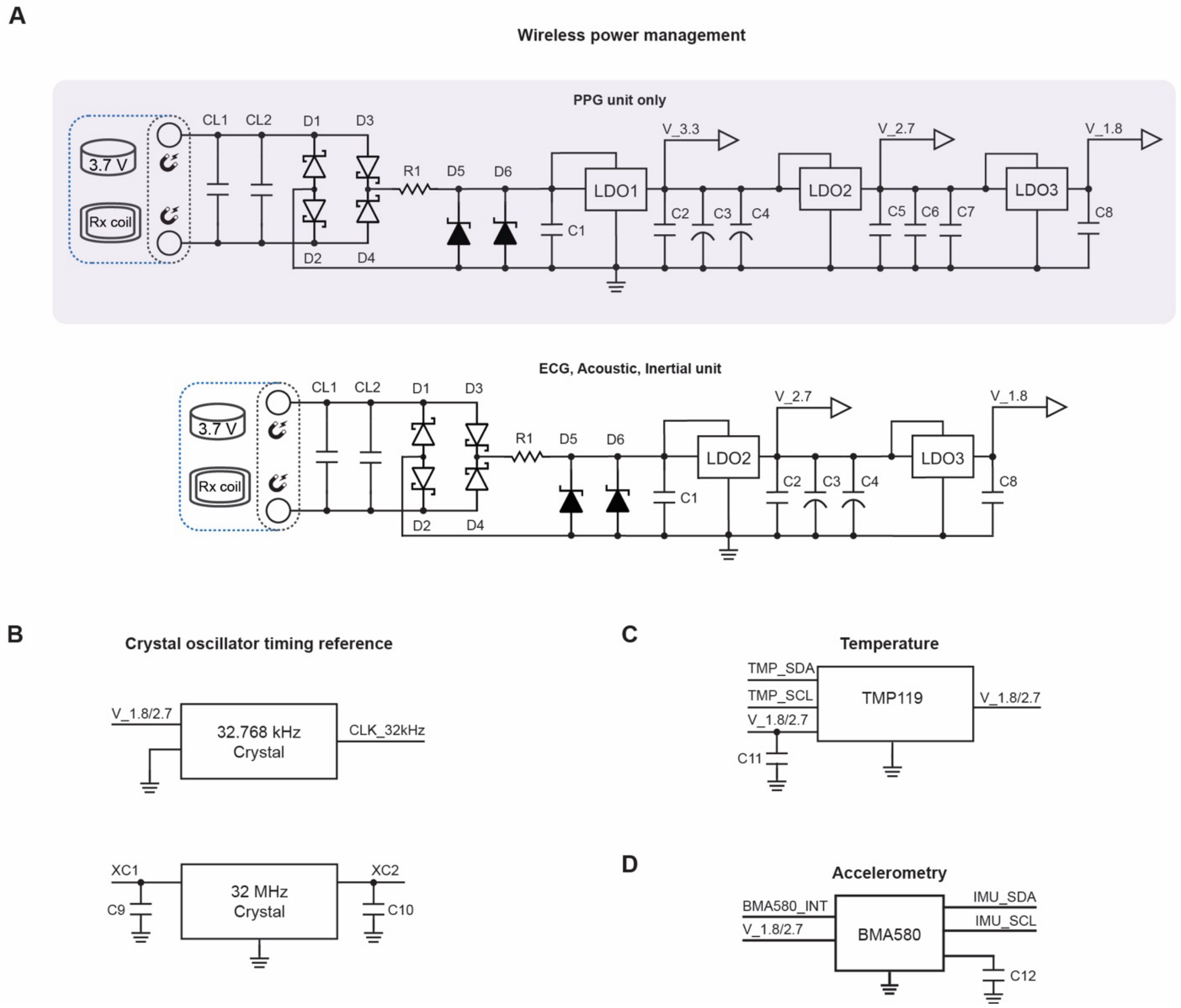


**Fig. S1. Shared circuit architecture of the button sensors**. **(A)** Power-management circuitry for operation from a magnetically coupled 3.7-V battery or wireless power receiver, including rectification, voltage protection, supercapacitor-based energy storage, and low-dropout voltage regulation. The photoplethysmography (PPG) button sensor incorporates an additional 3.3-V supply rail; the electrocardiography (ECG), acoustic, and inertial button sensors use supply rails of 2.7 and 1.8 V. **(B)** Crystal oscillator circuitry providing 32.768-kHz and 32-MHz timing references. **(C)** Digital temperature-sensing circuitry based on the TMP119. **(D)** Accelerometry circuitry based on the BMA580.

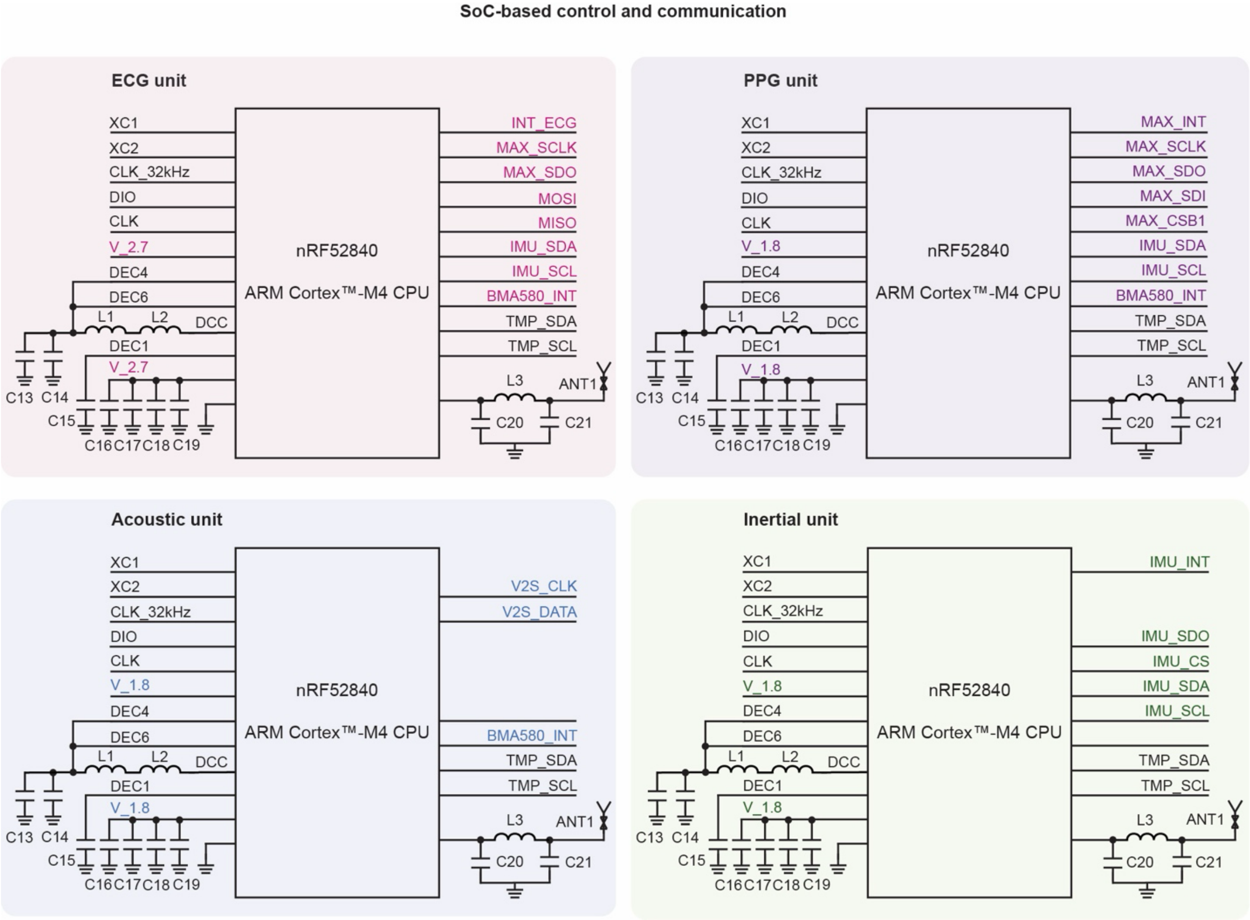


**Fig. S2. System-on-chip circuitry for control and wireless communication.** Circuit schematics of the ECG, PPG, acoustic, and inertial button sensors, each based on an nRF52840 system-on-chip with an Arm Cortex-M4 processor and integrated Bluetooth Low Energy (BLE) radio. The schematics show modality-specific peripheral interfaces, digital communication and interrupt lines, DC-to-DC converter circuitry, supply decoupling capacitors, and the radio-frequency antenna matching network.

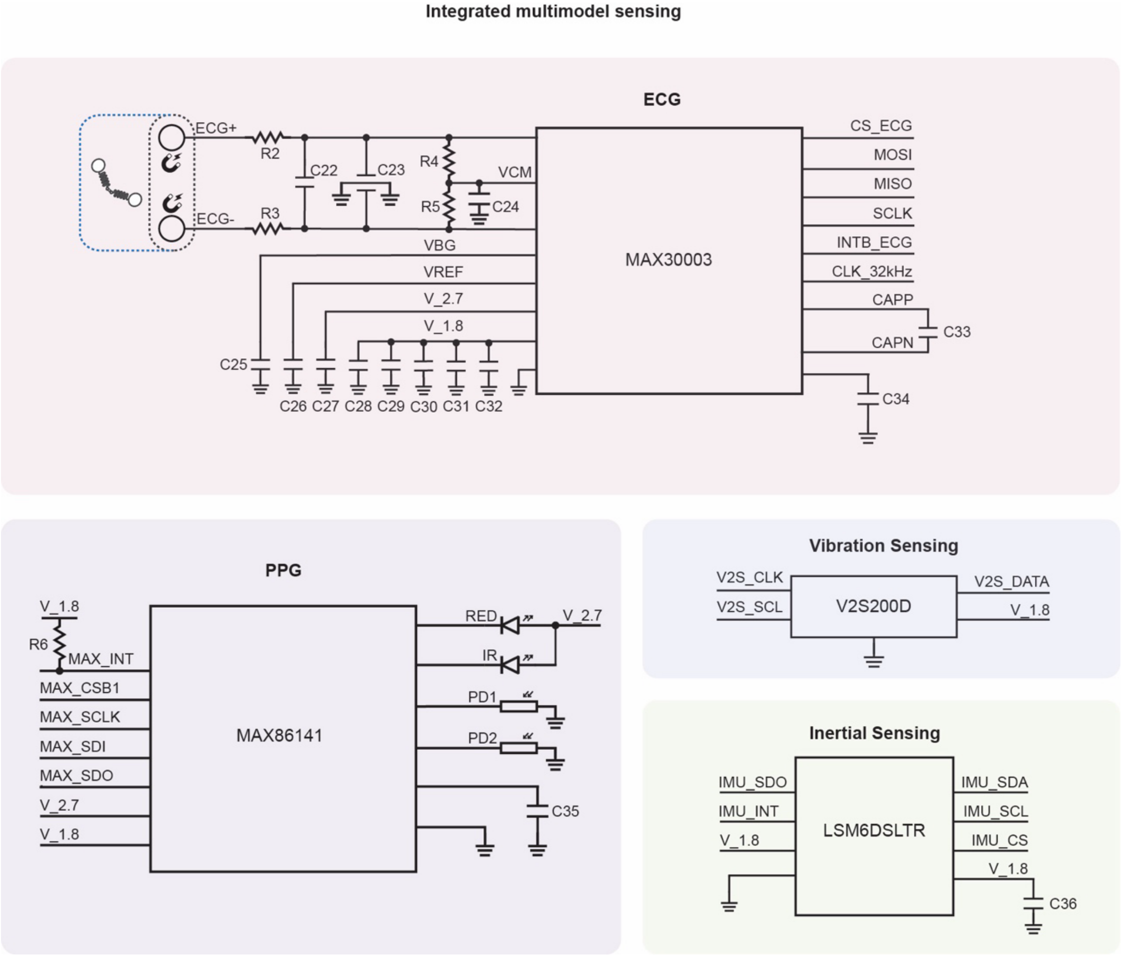


**Fig. S3. Modality-specific physiological sensing circuitry.** Circuit schematics of the electrophysiological, optical, acoustic, and inertial sensing interfaces. The ECG button sensor incorporates a biopotential analog front end (AFE) connected to a pair of skin-interfaced electrodes through magnetic contacts. The PPG button sensor incorporates an optical AFE with red and infrared light-emitting diodes and two photodiodes. The acoustic button sensor incorporates a vibration-sensing element, and the inertial button sensor integrates an inertial measurement unit with an accelerometer and gyroscope.

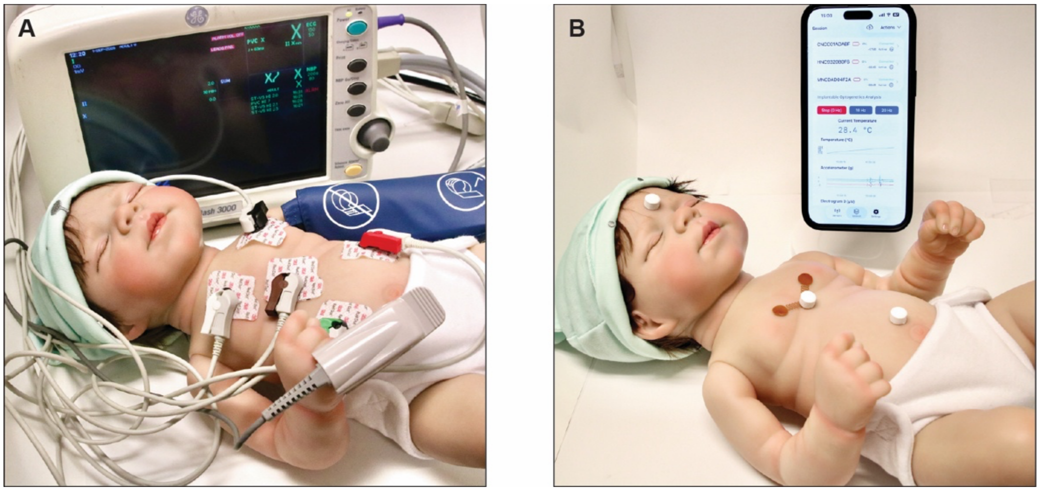


**Fig. S4. Comparison of conventional wired monitoring and wireless button sensor configurations on a neonatal manikin. (A)** Conventional monitoring configuration comprising a GE Dash bedside monitor, five ECG electrodes with conductive hydrogel interfaces, a finger-wrapped pulse oximetry probe, and an upper-arm blood pressure cuff, connected to the monitor by leads or tubing. **(B)** Wireless monitoring configuration comprising an ECG button sensor on the chest, a PPG button sensor on the forehead, and an acoustic button sensor on the abdomen. A nearby smartphone serves as the BLE data receiver for real-time visualization and cloud-based data transfer.

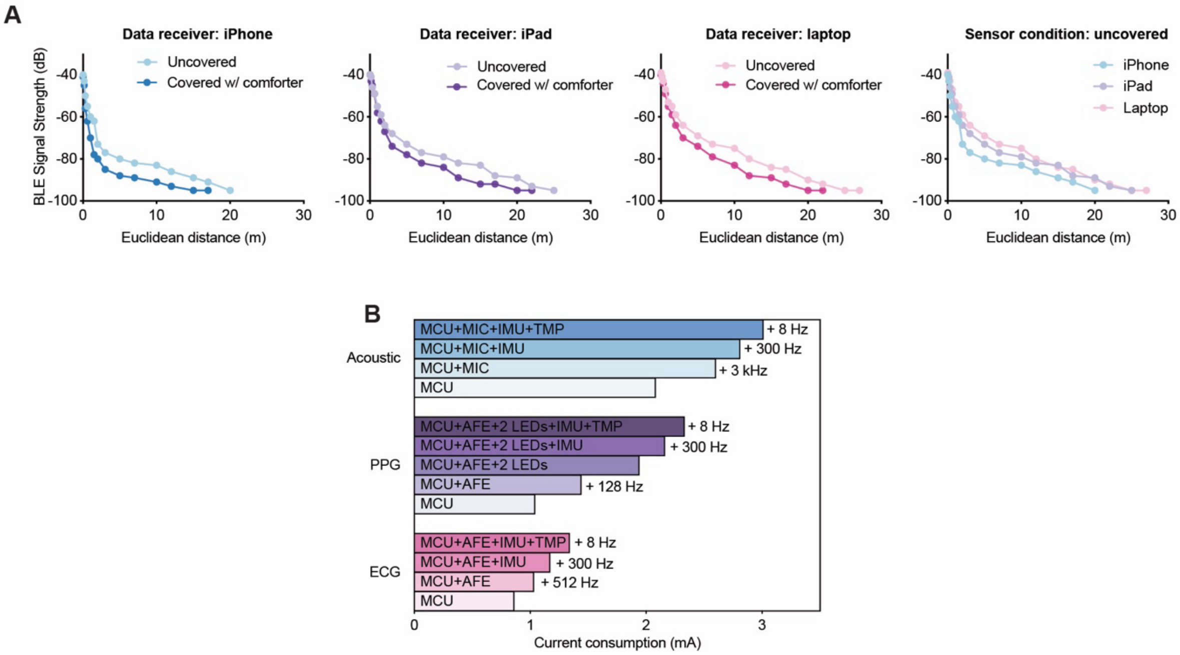


**Fig. S5. Characterization of wireless communication and current consumption. (A)** Received signal strength of BLE transmissions as a function of the separation between a button sensor and an iPhone, iPad, or laptop, with and without a comforter covering the button sensor. The rightmost plot compares the three receivers in the uncovered configuration. **(B)** Total current consumption of the acoustic, PPG, and ECG button sensors upon sequential activation of the microcontroller (MCU) and sensing components. Sampling rates of newly activated sensing modalities are indicated. AFE, analog front end; LED, light-emitting diode; MIC, microphone; IMU, inertial measurement unit; TMP, temperature-sensing integrated circuit.

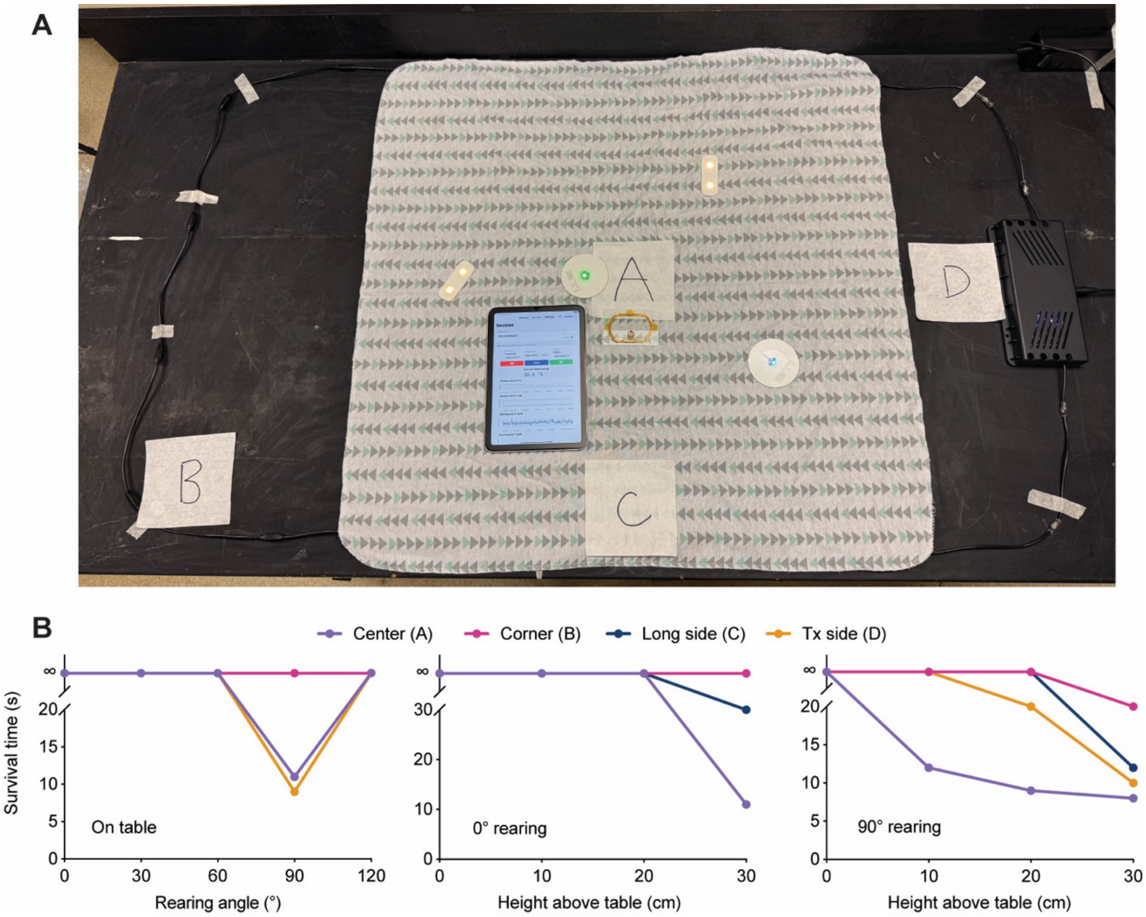



**Fig. S6. Spatial and angular dependence of wireless power transfer to supercapacitor-buffered button sensors. (A)** Photograph of the wireless power transfer (WPT) test setup, comprising a 2 × 4 ft transmitting antenna loop and a radio-frequency power source. Four positions within the loop are designated as the center (*A*), corner (*B*), long side (*C*), and transmitter side (*D*). A button sensor is coupled through magnetic contacts to a receiver coil tuned to 6.78 MHz and wirelessly transmits data to an iPad. **(B)** Operating time, defined as the duration over which the BLE connection is maintained under wireless powering with supercapacitor-based energy storage, as a function of receiver coil tilt angle at table level (left) and receiver coil height above the table at orientations parallel (middle, 0°) and perpendicular (right, 90°) to the plane of the transmitting antenna loop, at each of the four positions.

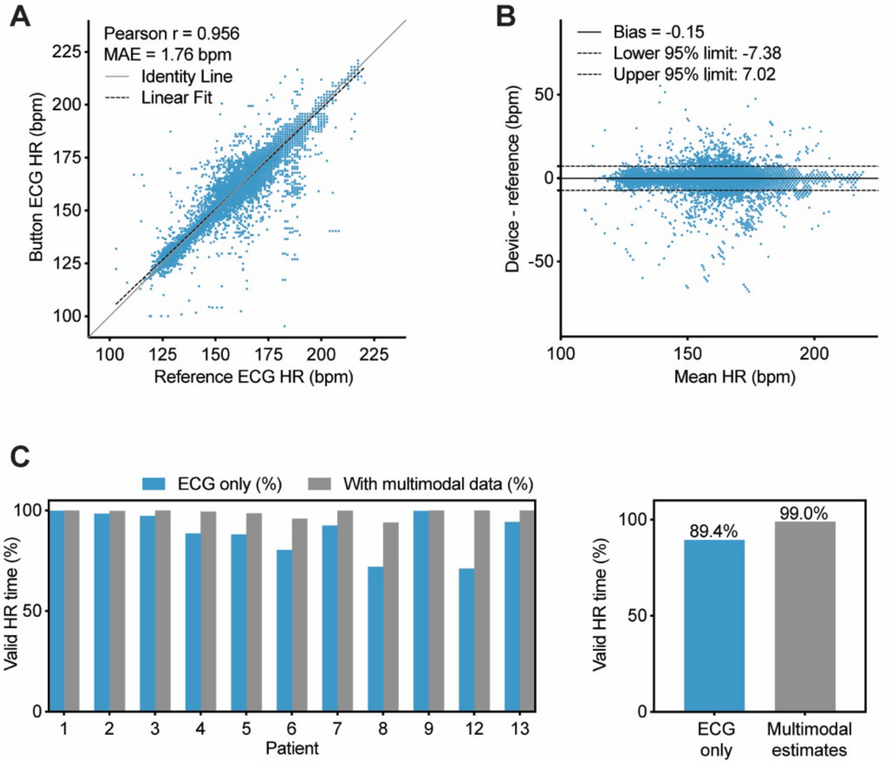



**Fig. S7. Agreement with reference electrocardiography and availability of heart rate estimates in preterm infants.** **(A)** Comparison of ECG button sensor–derived heart rate (HR) estimates with reference ECG–derived HR estimates across all preterm infants (n = 14), with the line of identity and linear regression fit. The Pearson correlation coefficient (r) is 0.956, and the mean absolute error is 1.76 beats $min^{-1}$. **(B)** Bland–Altman analysis of the same paired estimates, with differences (button sensor minus reference) plotted against their means. The solid line indicates the mean bias (−0.15 beats $min^{-1}$), and dashed lines indicate the 95% limits of agreement (−7.38 to 7.02 beats $min^{-1}$). **(C)** Availability of HR estimates across 11 preterm infants, with pooled availability increasing from 89.4% with only ECG data to 99.0% with integration of multimodal data.

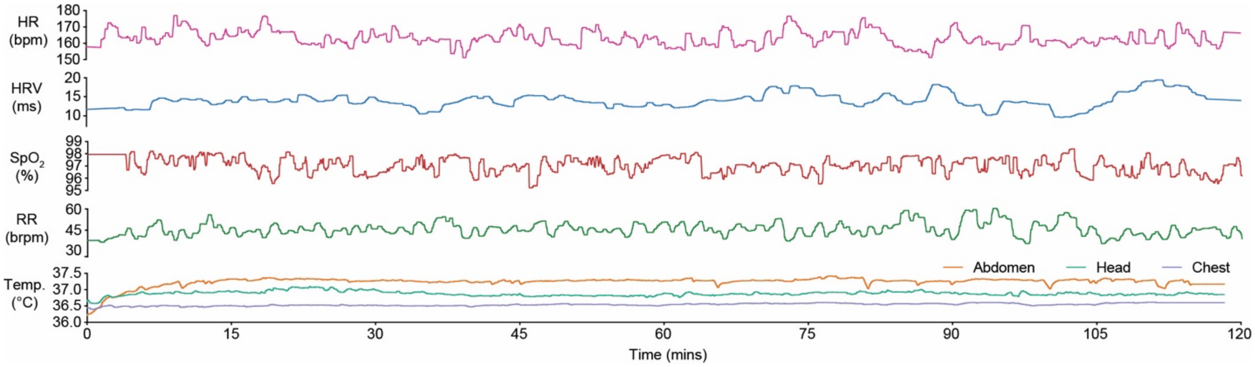


**Fig. S8. Extended multimodal physiological monitoring in a preterm infant.** Time series of heart rate (HR), heart rate variability (HRV; quantified as the standard deviation of normal-to-normal intervals, SDNN), peripheral oxygen saturation ($SpO_2$), respiratory rate (RR), and local skin temperature at the abdomen, head, and chest acquired with button sensors over a 120-min recording in an infant born at 29 weeks of gestation. HR remains predominantly between 155 and 175 beats $min^{-1}$, and $SpO_2$ remains predominantly between 95 and 98%, with temporal variations in HRV and RR. Skin temperatures remain relatively stable after an initial increase.

**Table S1. Electronic components used in the button sensors.** Component reference designators, nominal values or part numbers, and corresponding button sensor configurations for the circuit schematics in Figs. S1 to S3.

| Component Index | Description / Value | Device Used |
| --- | --- | --- |
| CL1+CL2 | 22 pF | All |
| D1-D4 | Schottky diodes (30 V) | All |
| R1 | 3 Ω | All |
| D5, D6 | Zener diode (5.6 V) | All |
| C1 | 2.2 µF | All |
| C2 | 1 µF | All |
| C3, C4 | 11 mF Supercapacitor | All |
| LDO1 | LP5907 | PPG |
| LDO2, LDO3 | LP5907 | All |
| C5 | 2.2 µF | All |
| C6 | 10 µF | PPG |
| C7 | 0.1 µF | PPG |
| C8 | 10 µF | PPG |
| C9, C10 | 12 pF | All |
| C11 | 0.1 µF | All |
| C12 | 0.1 µF | ECG, PPG, Acoustic |
| L1 | 15 nH | All |
| L2 | 10 nH | All |
| C13 | 1 µF | All |
| C14 | 47 nF | All |
| C15, C16 | 0.1 µF | All |
| C17 | 1 µF | All |
| C18 | 4.7 µF | All |
| C19 | 0.1 µF | All |
| C20, C21 | 1.5 pF | All |
| L3 | 9.1 nH | All |
| R2, R3 | 49.9 Ω | ECG |
| C22 | 1 nF | ECG |
| C23 | 10 pF | ECG |
| R4, R5 | 10 MΩ | ECG |
| C24 | 10 µF | ECG |
| C25 | 1 µF | ECG |
| C26, C27 | 10 µF | ECG |
| C28, C29 | 1 µF | ECG |
| C30 | 10 µF | ECG |
| C31, C32 | 0.1 µF | ECG |
| C33 | 1 µF | ECG |
| C34 | 1 nF | ECG |
| R6 | 10 kΩ | PPG |
| C35 | 1 µF | PPG |
| RED | QBLP601-IR4 | PPG |
| IR | QBLP601-IR3-2897 | PPG |
| PD1, PD2 | VEMD4010X02 | PPG |
| C36 | 0.1 µF | Inertial |
| ANT1 | AH168M245001-T | All |
| LDO1 | TPS7A2033PYCJR | PPG |
| LDO2 | TPS7A2027PYCJR | All |
| LDO3 | TPS7A2018PYCKR | All |

**Table S2. Demographic and clinical characteristics of participants in the neonatal intensive care unit (NICU) cohort.**

| Characteristic | Overall (n = 14) |
| --- | --- |
| Gestational age at birth, weeks | 27.5 ± 1.8 |
| Postmenstrual age at study, weeks | 30.3 ± 2.7 |
| Birth weight, g | 1058 ± 227 |
| Weight at study, g | 1334 ± 443 |
| Female sex, n (%) | 10 (71%) |
| **Respiratory support at study** | |
| CPAP, n (%) | 11 (79%) |
| Invasive mechanical ventilation, n (%) | 2 (14%) |
| Noninvasive mechanical ventilation, n (%) | 1 (7%) |
| $FiO_2$ at study, fraction | 0.24 ± 0.05 |
| PEEP, cm $H_2O$, mean ± SD* | 5.7 ± 1.0 |
| Caffeine therapy, n (%) | 14 (100%) |
| Antibiotic therapy, n (%) | 1 (7%) |
| Feeding during study, n (%) | 13 (93%) |
| Nursing care during study, n (%) | 6 (43%) |
| Central venous catheter present, n (%) | 4 (29%) |

Values are mean ± standard deviation or n (%), unless otherwise indicated. Percentages use N = 14 as the denominator. *PEEP is summarized among 13 participants with numeric values; one entry was recorded as N/A. $FiO_2$ was recorded as a fraction. CPAP, continuous positive airway pressure; $FiO_2$, fraction of inspired oxygen; NIMV, noninvasive mechanical ventilation; PEEP, positive end-expiratory pressure; SD, standard deviation.

**Table S3. Demographic and clinical characteristics of participants in the cardiac intensive care unit (CICU) cohort.**

| | **n (%)** | | **n (%)** |
| --- | --- | --- | --- |
| **Total Participants** | 14 | **Cardiac Physiology** | |
| **Age at enrollment** | | Biventricular | 8 (57) |
| 0-3 months | 6 (43) | Mixed / Distributive / Interstage | 4 (29) |
| 4-6 months | 5 (36) | Glenn | 2 (14) |
| 7-11 months | 2 (14) | **Primary cardiorespiratory intervention** | |
| 1-5 years | 1 (7) | Cardiac surgery | 7 (50) |
| **Sex assigned at birth** | | Catheter intervention | 4 (29) |
| Female | 9 (64) | Airway reconstruction | 1 (7) |
| Male | 5 (36) | None | 2 (14) |
| **Race / ethnicity** | | **Weight (kg)** | |
| American Indian or Alaska Native | 1 (7) | 0-3.0 | 2 (14) |
| Asian | 1 (7) | 3.1-6.0 | 5 (36) |
| Black or African American | 3 (21) | 6.1-9.0 | 6 (43) |
| Hispanic or Latino | 2 (14) | > 9.0 | 1 (7) |
| Multiracial and/or multiethnic | 1 (7) | **Height (cm)** | |
| White | 6 (43) | 40-49 | 3 (21) |
| **Primary Insurance Type** | | 50-59 | 4 (29) |
| Public | 3 (21) | 60-69 | 5 (36) |
| Private | 11 (79) | > 69 | 2 (14) |
| **Primary Cardiac Diagnosis** | | **Skin Color** | |
| Single Ventricle | 2 (14) | 0 - White | 5 (36) |
| Biventricular Complex Congenital | 4 (29) | 1 - Very light beige | 5 (36) |
| Vascular / Obstructive Pathology | 4 (29) | 2 - Light brown | 2 (14) |
| Other cardiac-respiratory anomaly, dysrhythmia, or disease | 4 (29) | 3 - Medium brown | 1 (7) |
| | | 4 - Dark brown | 1 (7) |

### Table S4. Comparison of button sensors with conventional wired monitors, commercial wireless monitors, and previously reported wearable physiological monitoring systems.

| | Commercial devices | | | Research articles | | | | This study |
|---|---|---|---|---|---|---|---|---|
| **Device** | **Standard of care (wired) [1]** | **ANNE One (Sibel Health) [2–7]** | **neoGuard (Neopenda) [8, 9]** | **Chung et al., 2019 [10]** | **Chung et al., 2020 [11]** | **Zhuang et al., 2025 [12]** | **Zhou et al., 2025 [13]** | **Button Sensors** |
| **Physical and skin interface** | | | | | | | | |
| **Dimensions** | N/A (bedside monitor + wired sensors) | N.R. | 42 × 36 × 14 mm[‡] | 65 × 45 × 2 mm | 75 × 35 × 8 mm | 90 × 50 × 0.5 mm | Chest: 89 × 38 mm | 10 × 8 × 2 mm (button) + 9 × 9 × 3 mm (battery); ≈0.4 mL per unit |
| **Weight** | N/A | N.R. | 22 g[‡] | N.R. | N.R. | 0.49 g | N.R. | 0.1 g |
| **Flexibility** | N/A | Y[‡] | N | Y | Y | Y | Y | N |
| **Wire-free at the bedside** | N | Y | Y | Y | Y | Y | Y | Y |
| **Attachment method** | Adhesive gel electrodes; SpO2 sensor wrap; temperature probe | Hydrogel/silicone-gel adhesive (chest); foam adhesive (limb)[‡] | Silicone headband (no adhesive) | Van der Waals adhesion (silicone layer) | N.R. | Wet-adhesive hydrogel fiber mat | Reusable elastomer adhesive (chest); hook-and-loop headband (forehead) | 2 conductive gels + 1 non-conductive adhesive (ECG); 1 non-conductive adhesive (PPG, acoustic, inertial) |
| **Mounting sites** | Chest (ECG); hand/foot (SpO2); trunk (temperature) | Chest; finger/foot | Forehead | Chest; foot | Chest; limb | Chest | Chest; forehead | Chest/head (ECG); head/wrist/foot/finger/palm (PPG); limb/neck/abdomen (acoustic/inertial) |
| **Disposable components** | Y (electrodes, SpO2 sensor) | N.R. | N (reusable headband) | N | N | N | Replaceable electrode board | Y (conductive gel electrodes) |
| **Target population** | Neonates (all GA) | Neonates of any GA to 2 y; adults | Neonates and infants; adults with extender | Neonates ≥28 wk GA (study) | Neonates 23–40 wk GA; children ≤4 y (study) | Adults | Neonates 0–7 d (study) | Neonates and pediatrics |
| **Power** | | | | | | | | |
| **Power source** | Mains (backup battery) | Rechargeable battery, wireless charging[‡] | Li-Po battery[‡] | Wireless power (NFC, 13.56 MHz), battery-free | Rechargeable Li-Po (wireless charging), coin cell, or battery-free (13.56 MHz) | Coin cell or battery pack; battery-free mode (13.56 MHz) | Rechargeable Li-Po | Rechargeable battery, magnetically interchangeable with optional wireless power |
| **Supported power consumption** | N/A | N.R. | N.R. | Peak 0.45 mA (ECG), 5 mA (PPG) | N.R. | <3 mA (active) | ≈5 mW (paired) | < 3 mA |
| **Operation duration** | Continuous (mains) | Chest ≤7 d; limb 36 h[‡] | ≤36 h[‡] | Unlimited within field | ≈30 h (45 mAh Li-Po); unlimited battery-free within 30–50 cm | ≥11.7 h (35 mAh); ≥100 h (300 mAh) | ≈14 h (chest); ≈22 h (forehead) | 12 h (ECG); 10 h (PPG) per charge (18 mAh); extended by battery swap |
| **Wireless power coverage** | N/A | N/A | N/A | ≈1,090 $cm^2$ | N.R. | N.R. | N/A | ≈8,360 $cm^2$ |
| **Sensing** | | | | | | | | |
| **ECG** | Y (3-lead) | Y, 512 Hz | N | Y, 200 Hz | Y, 504 Hz | Y, 500 Hz (single lead) | Y, 250 Hz | Y, 512 Hz |
| **Real-time heart rate** | Y | Y | Y (pulse rate) | Y | Y | Y | Y | Y |
| **HRV** | N.R. | N.R. | N | Y | N.R. | N | N | Y |
| **PPG** | Y | Y | Y | Y, 200 Hz | Y, 100 Hz | N | Y, 50 Hz | Y, 128 Hz |
| **$SpO_2$** | Y | Y[‡] | Y (±4%) | Y | Y | N | Y | Y |
| **Respiration** | Y (chest impedance) | Y (ECG, accelerometer) | Y (PPG-derived) | Y (ECG-derived) | Y (ECG, accelerometer) | N | Y (ECG-derived) | Y (ECG, PPG, accelerometer, sounds) |
| **Temperature** | Y (skin probe) | Y, ±0.3 °C | Y, ±0.3 °C | Y, 1 Hz | Y, ±0.1 °C, 0.2 Hz | N | Y, 1 Hz | Y, ±0.08 °C, 8 Hz |
| **Physical activity (3-axis accelerometer)** | N | Y | N | N | Y, 100 Hz | N | N | Y, 100 Hz |

| | Commercial devices | | | Research articles | | | | This study |
|---|---|---|---|---|---|---|---|---|
| **Device** | **Standard of care (wired) [1]** | **ANNE One (Sibel Health) [2–7]** | **neoGuard (Neopenda) [8, 9]** | **Chung et al., 2019 [10]** | **Chung et al., 2020 [11]** | **Zhuang et al., 2025 [12]** | **Zhou et al., 2025 [13]** | **Button Sensors** |
| **Body sounds** | N | N | N | N | Y (accelerometer-based) | N | N | Y (microphone, 3 kHz) |
| **Blood pressure** | Y (cuff, arterial line) | N | N | Y (PAT surrogate) | Y (PAT surrogate) | N | N | Y (PAT surrogate) |
| **Data and connectivity** | | | | | | | | |
| **Transmission link** | Wired | Bluetooth | Wireless (protocol N.R.) | NFC (≈25 cm) to host; host BLE (≤20 m) | BLE (>10 m) | BLE | BLE | BLE (>20 m) |
| **Units per patient / patients per receiver** | Multiple wired sensors / 1 monitor per patient | 2 / N.R. | 1 / ≤15 per tablet | 2 / 1 (one-to-one) | 2 / N.R. | 1 / 1 | 2 / N.R. | Multiple, N-to-one |
| **Data receiver hardware** | Bedside monitor; central station | Tablet (ANNE View app) | Tablet (NeoMonitor app) | NFC reader + tablet PC | N.R. | Smartphone (Android app) | Phone/tablet app | Phone/tablet/laptop |
| **Cloud database / real-time visualization** | Central station | N (2021); SDK for third-party software (2024) | Y (backend repository) | N | N.R. | N | Y (sync when online) | Y (online data viewer) |
| **Clinical and practical** | | | | | | | | |
| **Regulatory status** | FDA-cleared | FDA 510(k): K221530 (neonates to 2 y); K211305, K223711, K240251 (older patients) | CE (Class IIb, EU MDR) | Investigational | Investigational | Investigational | Investigational (Ethiopian FDA study approval) | Investigational |
| **Clinical validation** | N/A | 137 neonates, 25–42 wk GA (K221530) | Pilot: 49 newborns/infants (USA, Uganda) | Neonates in 2 level III NICUs | 50 patients, NICU/PICU (n = 20 for HR, SpO2) | 18 volunteers; 1 intraoperative and 1 postoperative ICU patient | 25 neonates, Ethiopian NICU (592 h) | 14 preterm infants, 14 cardiac infants |

Y, yes; N, no; N.R., not reported; N/A, not applicable; GA, gestational age; PAT, pulse arrival time.

[‡]Manufacturer specification (product page or brochure), not reported in a peer-reviewed or regulatory document.
